# Harnessing clinical codes to study health outcomes in trans people: Derivation of a transgender phenotype using UK electronic health records

**DOI:** 10.64898/2026.12.16.26369485

**Authors:** Kirsten J Hainey, Paul J Connelly, Richard J Shaw, Frederick K Ho, Rachel Thomson, David N Blane, Bhautesh D Jani, Desmond D Campbell, Robert W Aldridge, Christian Delles, Kirstin R Mitchell, S Vittal Katikireddi

## Abstract

**Introduction:** Reliance on surveys in general and clinical samples to quantify health outcomes in the transgender (trans) population is problematic because of the non-representative nature of these datasets. Administrative datasets and electronic health records (EHR) are potentially more representative and could provide generalisable estimates, but are hampered by the absence of variables directly recording gender identity.

**Objectives:** An alternative is to ascertain a phenotype based on clinical codes and prescribing data. Using this approach, we sought to ascertaining a UK-based trans cohort from a large representative primary care EHR.

**Methods:** Drawing on multidisciplinary clinical expertise, we selected medical and surgical codes and prescribing data potentially relevant to trans identity to develop a data phenotype to ascertain trans and cisgender identities in the UK Clinical Practice Research Datalink (CPRD), using both GOLD and Aurum databases. A public involvement group provided feedback on our approach to ascertainment and its limitations, influencing phenotype development.

**Results:** The proposed phenotypes for CPRD GOLD and Aurum incorporated 23 and 75 diagnostic codes, and 538 and 271 prescribing codes respectively. Differing levels of ascertainment certainty were reflected in the development of “definite”, “probable” and “possible” trans phenotypes, and additional data phenotypes were developed to ascertain trans masculine and trans feminine identities. Applying these phenotypes to the CPRD GOLD and Aurum databases, we ascertained 37,102 people as trans between 1^st^ January 1997 and 31^st^ December 2023, with 5,225 in GOLD and 31,877 in Aurum. Ascertainment of trans people in CPRD increased over time from 0.01% in 1997 to 0.11% in 2023. In comparison to UK census estimates, the phenotype ascertained fewer people in CPRD to be trans.

**Conclusions:** These trans phenotypes will facilitate future research investigating health outcomes in the trans population, facilitating administrative healthcare data as potential datasets for such research.

## Introduction

Gender modality describes the relationship between a person’s sex assigned at birth and their gender identity, with cisgender and transgender (trans) being the most common gender modalities. ^1^ Cisgender people are those whose gender identity and sex assigned at birth are congruent, whereas trans people are individuals whose gender identity and sex assigned at birth are not aligned. Non-binary people are those who gender identity sits beyond the man/woman binary, and they may identify as trans, although not all non-binary people see themselves as trans.^2^ Throughout this article, we will use trans as shorthand for trans, non-binary and otherwise gender diverse people. However, we recognise the diversity and heterogeneity within the trans population and acknowledge not all gender minority people identify as trans.

Quantifying the trans population living in the UK has been challenging because of limited data sources recording gender modality. The 2021 Census in England and Wales, and 2022 Census in Scotland were the first in the UK to capture population-wide data about gender modality, although different data gathering approaches limit comparison within the UK data.^3,4^ In England and Wales, 0.5% of people reported their gender identity differed from the sex assigned to them at birth, and in Scotland, 0.44% of the adult population reported trans history. Uncertainty about the validity of the question used to enquire about gender identity in England and Wales has resulted in the downgrading of these estimates to official statistics in development,^5^ however, at time of writing, these data remain the only national population estimates of trans identity for the UK.

Within the trans population, experiences of transition are highly individualised and will depend on personal preferences, life circumstances and both availability and accessibility of services providing gender-affirming care. Some people will pursue medical or surgical gender-affirming care, whilst others may opt for social transition – which may include changing their name and pronouns, altering their appearance and changing their social roles without seeking medical intervention.^6^ In the UK, long waiting times to access gender-affirming care through the National Health Service (NHS) mean some trans people will access private providers or may choose to self-administer non-prescribed gender-affirming medications.^7^

Describing health outcomes in gender minority people has historically relied on cross-sectional surveys or convenience samples often from those accessing services providing gender-affirming care.^8–10^ These sample populations have typically been small, self-selecting and non-representative, raising concerns about selection and ascertainment biases, and the lack of power in studies identifying associations with health outcomes. Most population-wide health datasets do not capture data describing gender identity, meaning analyses utilising electronic health records (EHR) have been limited to date. However, EHRs do capture data on diagnoses and interventions related to trans identities, such as gender incongruence or gender-affirming surgeries, for those who have chosen medical transition. Gender-affirming treatments tend to be distinctive allowing the possibility of identifying trans individuals from their health records. In recent years, this data phenotyping approach has been applied in EHRs to identify trans people within health databases, predominantly in North America.^11–16^ This has allowed epidemiological study of health outcomes in large datasets with comparison to cisgender people, but, to date, there has been limited application of such an approach in UK datasets.^17,18^ Beyond descriptive epidemiology, longitudinal EHR data holds potential to allow application of causal approaches to investigate the effects of treatment and health services, addressing a significant literature gap.

We aimed to develop a data phenotype for ascertaining people as trans using medical and procedural codes and prescribing data in EHRs in the UK, which when applied produces a dynamic cohort of people ascertained as trans for use in subsequent health research.

## Methods

### Data sources

To develop the data phenotype, we used de-identified, longitudinal primary care data from the Clinical Practice Research Datalink (CRPD). CPRD comprises two datasets, GOLD and Aurum, which reflect two different software systems used for EHRs in primary care in the UK (Vision and EMIS respectively).^19,20^ We included both datasets in our analysis, but differences in their clinical coding required separate data phenotypes be developed for each database. CPRD GOLD captures around 4% of the current UK population and is considered broadly representative in terms of age and sex.^21^ CPRD Aurum included around 13% of the English population in September 2018, although this is expected to rise.^20^ Although a smaller cohort, GOLD provides data from all regions of the UK, whereas Aurum only includes data from patients registered at practices in England.

### Study Population

Data from CPRD GOLD and Aurum between 1^st^ January 1997 to 31^st^ December 2023 were used to develop and apply the data phenotype. Adults aged between 16 and 74 years of age during this study period were eligible for inclusion, provided their record met the acceptable research quality standards as defined by CPRD.^20,21^ Individuals were included from the latest of: study start date, date of 16^th^ birthday, current practice registration date, or practice data “up to standard” date (a data quality measure used in CPRD GOLD only).^21^ Exclusion of individuals occurred at the earliest of: study end date, date of death, date of transfer out of a CPRD practice or date of practice’s last data submission. In addition, people with variation in sex characteristics (VSC) (otherwise known as disorders of sexual development or intersex conditions) were excluded.

### Development of the Phenotype

The data phenotype to ascertain people as trans was developed in a multistage process, and included input from epidemiologists, clinical experts and a patient and public involvement (PPI) group (Supplementary Appendix 1). First to identify relevant clinical codes, the lead author searched the CPRD code browsers for GOLD and Aurum to identify all candidate codes potentially relevant to trans identities, using the following search terms: *trans*, *gender*, *dysphori*, *identity*, *assign*, *affirm*, *non-b*, *non b*, *nonb*. Medications relevant to gender-affirming care identified from the BNF chapters relevant to oestrogen and testosterone therapies were searched in the CPRD code browsers to identify specific medication codes. The included codes were intentionally broad to reflect changes in terminology describing minoritised gender identities across the study period. Similarly, the approach to compiling medication lists was inclusive, seeking to reflect both current clinical practice and historic gender-affirming treatment profiles in use over the last 25 years. This initial list of codes was refined by two clinically trained authors (KJH and SVK) to exclude terms deemed irrelevant or insufficiently specific in ascertaining trans people. This included removal of medications inconsistent with gender-affirming care (e.g. vaginally-administered oestrogens).

The resultant list of candidate codes was reviewed independently by a multidisciplinary clinical expert group, which included representation from endocrinology, primary care, and public health. The group considered the clinical appropriateness of codes in ascertaining trans people within a primary care dataset. A meeting of this expert group was held to discuss the candidate codelist. Codes for exclusions of individuals with VSC and codes discarded when compiling the codelist were also reviewed by the expert group to ensure agreement. Consensus was sought and achieved through discussion on the codes to be included in the phenotype, and in the levels of certainty of ascertainment as either definitive or suggestive of trans identities.

A PPI group of trans and non-binary people was convened to support the decision-making. Members were recruited by an advert disseminated through trusted third sector organisations supporting trans people in Scotland. The group included six lay participants with lived experience of trans masculine, trans feminine and non-binary identities. The group provided feedback on the ascertainment process and codelists compiled by the expert group, making suggestions which were integrated into the ascertainment approach. They also provided input on the choice of language and terminology used to describe the ascertainment process and the subgroups arising from it. Finally, they contributed insights into limitations of the ascertainment process and how these might be mitigated or acknowledged by researchers applying the phenotype in future research.

### Ascertainment by the Phenotype

Individuals were ascertained as trans using at least one of: medical codes related to trans identities; surgical codes related to gender affirming procedures: or sex-discordant hormonal prescribing (e.g. where an individual registered as male in CPRD is prescribed oestrogens or an individual registered in CPRD as female is prescribed testosterone). Based on clinical expertise and feedback from the PPI group, the phenotype was amended to include three levels of certainty of ascertainment: definite, probable and possible subgroups. Medical and procedural codes were determined to be either definitive of trans identity (e.g. codes such as gender dysphoria or gender reassignment patient) or suggestive of trans identity (e.g. referred to gender identity clinic).

Those ascertained by medical or surgical codes considered definitive of trans identities were allocated to the “definite” group. Where individuals had sex-discordant hormonal prescribing and the presence of another code suggestive of trans identity or two or more different codes suggesting trans identity, they were included in the “probable” group.

Individuals ascertained on the basis of sex-discordant hormone prescribing alone were allocated to the “possible” group. Additional exclusion criteria were applied to the trans probable and possible groups to improve the specificity of the ascertainment process (Supplementary Appendix 2). This included removing individuals who might be prescribed sex-discordant hormones for other clinical reasons (e.g. men receiving oestrogens as treatment for prostate cancer). Additionally, these exclusions sought to remove those who had been referred to or attended a gender identity clinic without further evidence of trans identity, and individuals with only codes relevant to childhood gender dysphoria without additional evidence suggesting trans identity in later life.

To allow disaggregation of the trans cohort, additional categorisation sought to define specific gender identities and produced three subgroups: trans masculine, trans feminine and gender diverse. The trans masculine and trans feminine groups were defined by codes determined to be specific to the respective gender identities (e.g. codes relating to mastectomy or detailing transition such as “female to male”) or by prescribing of gender-affirming therapies (based on masculinising or feminising therapies respectively). Where there was insufficient information in CPRD to determine a specific subgroup, individuals were allocated to the other gender diverse grouping (which will likely include individuals who identify as trans masculine, trans feminine, non-binary and other gender identities).

### Analysis

We used descriptive statistics to describe the trans cohort ascertained in total in CPRD and in each of its databases, and by subgroups relating to certainty of ascertainment and specific gender identity. When reporting annual proportion of trans identities within CPRD, the adult population (aged 16 to 74 years) of CPRD in each calendar year of the study period was used as the denominator. In-keeping with the recommendations of the World Professional Association for Transgender Health (WPATH), we have refrained from using “prevalence” as pathologizing terminology and instead describing proportions of ascertainment.^22^ To assess the representativeness of the trans cohort ascertained using our phenotyping approach, we compared the size of our trans cohort with data from the 2021 Census in England and Wales, and 2022 Census in Scotland. All analyses were undertaken using R version 4.4.1.^23^

## Results

### Trans Phenotype

In total, we identified 23 transgender related medical and surgical codes in CPRD GOLD and 75 in CPRD Aurum (Table 1). When considering the certainty of ascertainment, there were 18 codes in GOLD and 53 in Aurum considered definitive of trans identity. Five codes in GOLD and 22 codes in Aurum were considered suggestive of trans identity, but were insufficient in isolation (full codelists in Supplementary Appendices 3 and 4). For gender-affirming surgeries, four codes in GOLD and 20 codes in Aurum were identified. On reviewing hormonal prescribing data, we identified 470 oestrogen prescriptions codes in GOLD and 220 in Aurum, and 68 testosterone codes in GOLD and 51 in Aurum, which were relevant to ascertainment of trans people using sex-discordant hormonal prescribing data. In total, 56 codes in GOLD and 88 codes in AURUM were used to define VSC conditions (Supplementary Appendix 5). Based on this VSC definition, we excluded 21 and 135 people from the study population in GOLD and Aurum respectively.

**Table 1.** Trans phenotype for CPRD GOLD and Aurum, grouped by certainty of ascertainment.

| **Group** | **Codes** |
|---|---|
| Trans definite | Clinical codes determined to be definitive of trans identity after consultation with multidisciplinary expert group and PPI group.<br>(n=18 in CPRD GOLD and n=53 in CPRD Aurum)<br>Includes individuals with codes relating to gender-affirming surgical procedures<br>(n=4 in CPRD GOLD and n=20 in CPRD Aurum)<br>**OR**<br>Individuals with dual ascertainment by clinical codes **AND** sex-discordant hormonal prescribing. |
| Trans probable | Sex-discordant hormonal prescribing:<br>• Men prescribed oestrogen therapies<br>• Women prescribing testosterone therapies<br>(Oestrogens: n=470 in CPRD GOLD and n=220 in CPRD Aurum; Testosterones: n=68 in CPRD GOLD and n=51 in CPRD Aurum)<br>**AND**<br>A single code determined to be suggestive of trans identity after consultation with multidisciplinary expert group and PPI group.<br>(n=5 in CPRD GOLD and n=22 in CPRD Aurum)<br>**OR**<br>Multiple codes determined to be suggestive of trans identity after consultation with multidisciplinary expert group and PPI group.<br>(n=5 in CPRD GOLD and n=22 in CPRD Aurum) |
| Trans possible | Sex-discordant hormonal prescribing only – where patients registered in CPRD as male were prescribed oestrogen therapies (in the absence of codes related to prostate cancer diagnosis).<br>(n= 470 in CPRD GOLD and n= 220 in CPRD Aurum) |

For determining specific gender identities of the trans cohort, one code in GOLD and 11 codes in Aurum reflected masculine identities (full codelist in Supplementary Appendices 6 and 7). Individuals with these codes or in receipt of masculinising hormonal therapies were allocated to the trans masculine group. One codes in GOLD and eight codes in Aurum reflected feminine identities. A trans feminine group included those with the feminine codes or where feminising hormonal therapies were prescribed. Where no codes or prescribing data indicated a specific gender identity or where evidence of gender identity within a single record was conflicting, individuals were included in the gender diverse group. Three codes relevant to non-binary identity were identified in Aurum, but none were found in GOLD (Supplementary Appendix 7).

### Trans Cohort

In total, 37,102 people were ascertained as trans in CPRD between 1^st^ January 1997 and 31^st^ December 2023, with 5,225 and 31,877 people ascertained in GOLD and Aurum respectively (Figure 1). Summary statistics describing the demographics of the trans cohort are reported in Table 2. There were 132,602 person-years of follow up in the identified cohort, with a mean duration of follow up of 3.6 years in the whole cohort, with total follow up durations of 24,672 and 107,929 person-years in GOLD and Aurum respectively. Mean duration of follow up was greater in GOLD at 4.7 years compared to 3.4 years in Aurum. The mean age at ascertainment was 29.4 years, although the age of ascertainment was skewed towards the youngest age groups with 52.5% of the cohort aged between 16 and 24 years at ascertainment (median age of ascertainment: 25 years). The GOLD and Aurum cohorts had similar patterns of age at ascertainment and year of birth.

**Figure 1a.**
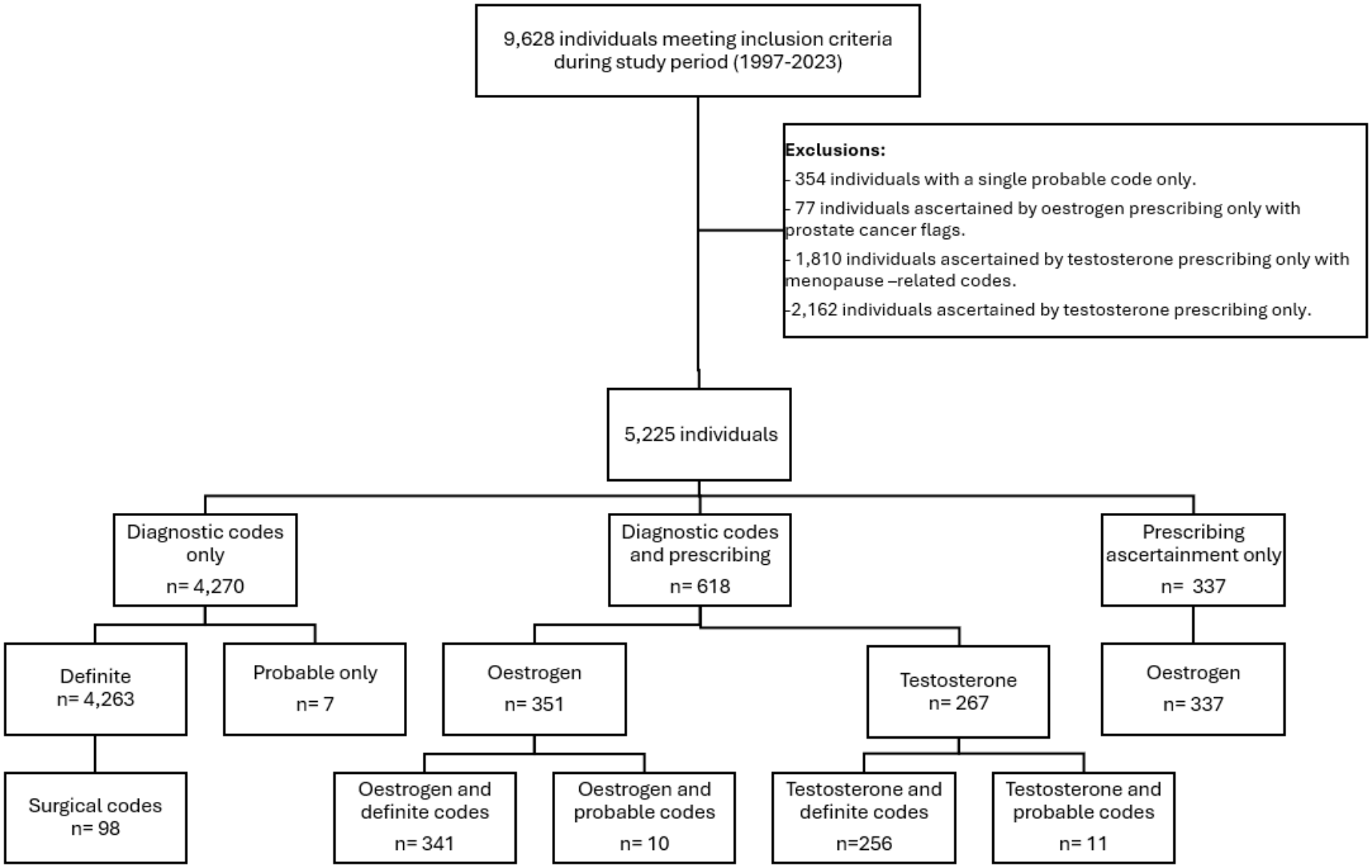
Flowchart demonstrating the ascertainment process for the trans cohort in CPRD GOLD.

**Figure 2b.**
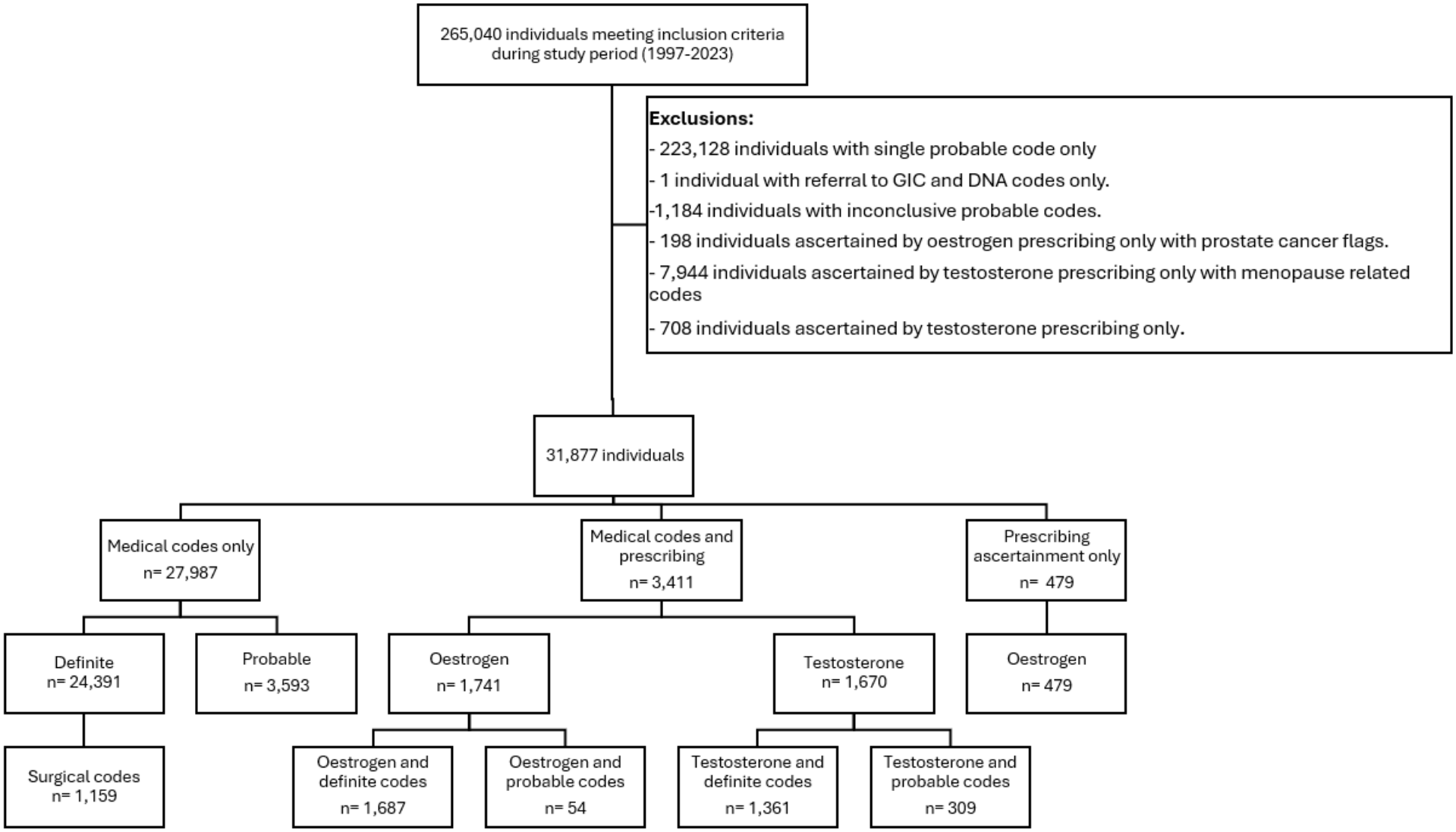
Flowchart demonstrating the ascertainment process for the trans cohort in CPRD Aurum.

**Table 2.** Characteristics of the cohort ascertained as trans using the data phenotyping approach in adults in CPRD between 1^st^ January 1997 and 31^st^ December 2023, for the total cohort and by database.

| **Characteristic** | **Total CPRD trans cohort** | **CPRD GOLD trans cohort** | **CPRD Aurum trans cohort** |
|---|---|---|---|
| **n** | 37,102 | 5,225 | 31,877 |
| **Year of ascertainment** (n, %) |  |  |  |
| 1997-1999 | 705 (1.9) | 146 (2.8) | 559 (1.8) |
| 2000-2004 | 1,674 (4.5) | 413 (7.9) | 1,261 (4.0) |
| 2005-2009 | 2,545 (6.9) | 511 (9.8) | 2,034 (6.4) |
| 2010-2014 | 5,235 (14.1) | 1,071 (20.5) | 4,164 (13.1) |
| 2015-2019 | 12,370 (33.3) | 1,649 (31.6) | 10,721 (33.6) |
| 2020-2023 | 14,573 (39.3) | 1,435 (27.5) | 13,138 (41.2) |
| **Total person-years of follow up** | 132,601.6 | 24,672.3 | 107,929.3 |
| **Mean duration of follow up** (years) | 3.6 | 4.7 | 3.4 |
| **Gender Identity** (n, %) |  |  |  |
| Trans feminine | 4,813 (13.0) | 716 (13.7) | 4,097 (12.9) |
| Trans masculine | 5,272 (14.2) | 272 (5.2) | 5,000 (15.7) |
| Non-binary | 917 (2.5) | n/a | 917 (2.9) |
| Other gender diverse | 26,100 (70.3) | 4,237 (81.1) | 21,863 (68.6) |
| **Mean age at ascertainment** (years) | 29.39 | 30.03 | 29.28 |
| **Age at ascertainment** (n, %) |  |  |  |
| 16-24 years | 19,486 (52.5) | 2,654 (50.8) | 16,832 (52.8) |
| 25-39 years | 10,724 (28.9) | 1,463 (28.0) | 9,261 (29.1) |
| 40-59 years | 5,638 (15.2) | 936 (17.9) | 4,702 (14.8) |
| 60-74 years | 1,254 (3.8) | 172 (3.3) | 1,082 (3.4) |
| **Year of Birth** (n, %) |  |  |  |
| 1920 – 1939 | 191 (0.5) | 41 (0.8) | 150 (0.5) |
| 1940 – 1959 | 2,705 (7.3) | 498 (9.5) | 2,207 (6.9) |
| 1960 – 1979 | 6,962 (18.8) | 1,134 (21.7) | 5,828 (18.3) |
| 1980 – 1999 | 19,275 (52.0) | 2,683 (51.3) | 16,592 (52.1) |
| 2000 – 2007 | 7,969 (21.5) | 869 (16.6) | 7,100 (22.3) |
| **Practice region** (n, %) |  |  |  |
| North East | 1,057 (2.8) | 31 (0.6) | 1,026 (3.2) |
| North West | 7,815 (21.1) | 293 (5.6) | 7,522 (23.6) |
| Yorkshire and The Humber | 1,334 (3.6) | 45 (0.9) | 1,289 (4.0) |
| East Midlands | 1,170 (3.2) | 58 (1.1) | 1,112 (3.5) |
| West Midlands | 4,275 (11.5) | 214 (4.1) | 4,061 (12.7) |
| East of England | 1,061 (2.9) | 167 (3.2) | 894 (2.8) |
| London | 5,444 (14.7) | 302 (5.8) | 5,142 (16.1) |
| South East | 7,479 (20.2) | 578 (11.1) | 6,901 (21.6) |
| South West | 4,142 (11.2) | 251 (4.8) | 3,891 (12.2) |
| Wales | 1,415 (3.8) | 1,415 (27.1) | 0 |
| Scotland | 1,718 (4.6) | 1,718 (32.9) | 0 |
| Northern Ireland | 192 (0.5) | 153 (2.9) | 39 (0.1) |

The most common ascertainment pathway in both databases were the definite diagnostic codes, representing 81.6% (n = 4,263) and 76.5% (n = 24,391) of the cohort in GOLD and Aurum respectively (Figure 1). The most common code observed was “[X] Gender identity disorders” in GOLD and “Gender dysphoria” in Aurum. In the whole cohort, 4029 people (10.8%) were ascertained by both trans-related codes and sex-discordant hormonal prescribing, and 1257 people (3.4%) had codes reporting gender-affirming surgeries.

In total, 337 people in GOLD and 479 people in Aurum were ascertained based on sex-discordant hormonal prescribing only. This group comprised individuals registered as male and receiving oestrogens after the removal of those with medical codes indicating prostate cancer, where oestrogen-based therapies may be prescribed.^24,25^ Ascertainment in the cohort registered as female and receiving testosterone therapies was more challenging, with 7,774 and 17,009 people initially identified in GOLD and Aurum respectively based on this criteria only. Removal of individuals with menopause-related codes excluded 1,810 people from GOLD and 7,944 from Aurum. However, even after their exclusion, the mean age of ascertainment in those ascertained by testosterone-based prescribing only was 48 years in GOLD and 50 years in Aurum. Because of potential for overlap with women prescribed testosterone treatment as an adjunct to hormone replacement therapy in management of hypoactive sexual desire in menopause,^26^ individuals ascertained on the basis of sex-discordant testosterone prescribing alone were removed from the final cohort. In total, GOLD retained 267 individuals receiving testosterone-based prescribing alongside other medical codes suggesting trans identity, and Aurum retained 1670 individuals.

**Figure 2.**
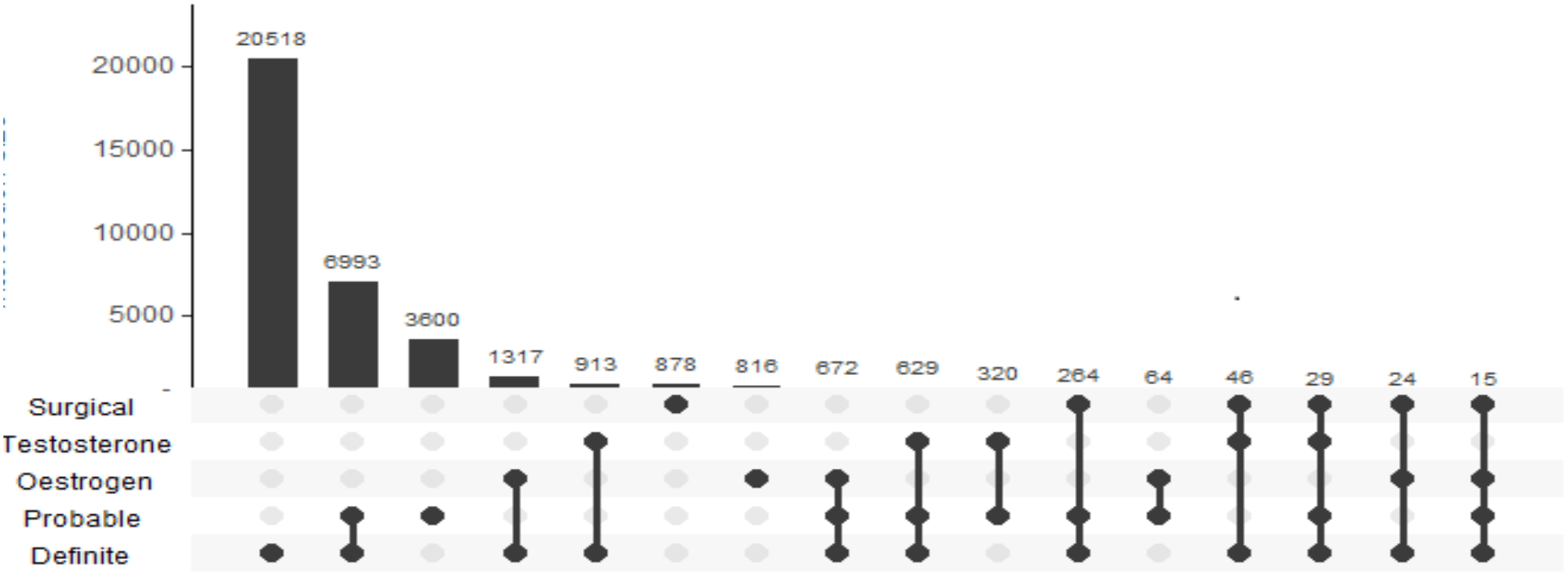
Upset plot showing ascertainment of the trans cohort by ascertainment pathway for the whole CPRD cohort, by definite, probable and surgical codes, and sex-discordant hormonal prescribing (either oestrogen or testosterone based).

Specific gender identities could be ascertained for 11,002 individuals (29.5%) in the cohort, with 5,272 trans masculine people and 4,813 trans feminine people identified. For 26,288 people, specific gender identity could not be ascertained using CPRD data or records contained conflicting evidence. They comprise the gender diverse group. In Aurum, 917 people within the cohort were ascertained as non-binary based on specific codes. Some non-binary people are likely to be captured with the trans population ascertained in CPRD based on both general codes related to gender incongruence and by sex-discordant hormonal prescribing. However, the limited use of non-binary codes and highly individualised treatment pathways mean this group were not easily identified. Therefore, it is likely that each subgroup will include some non-binary people. Characteristics of these subgroups are reported in Supplementary Appendix 8. The patterns of age at ascertainment as trans, year of ascertainment and year of birth were the same across the trans feminine, trans masculine and otherwise gender diverse groups. However, the mean age was greater in the trans feminine group (trans feminine: 34.6 years, trans masculine: 28.4 years, otherwise gender diverse: 28.7 years). The non-binary group had the youngest mean age of ascertainment (26.4 years) and a shorter duration of follow up, reflecting the predominant ascertainment of the non-binary group from 2015 onwards (99.7%).

When examining ascertainment of trans people in CPRD over time, the proportion of trans people increased from 0.01% in 1997 to 0.11% in 2023 (Figure 3). Ascertainment was greater in Aurum compared to GOLD across the study period. Although both databases showed an increase in ascertainment between 1997 and 2023, Aurum had a greater increase in ascertainment with 0.13% of people ascertained by trans in 2023.

**Figure 3.**
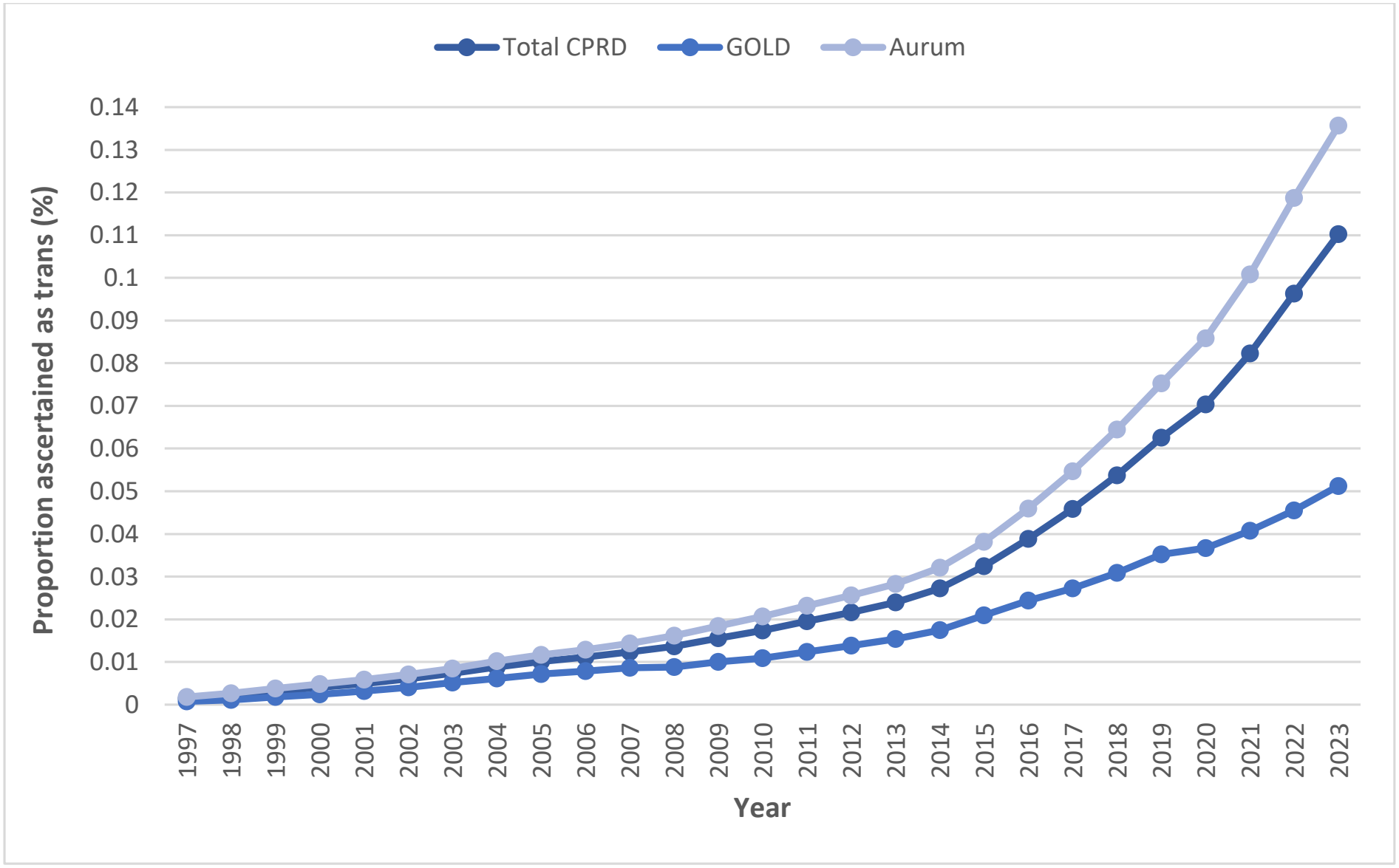
Line graph demonstrating ascertainment as trans using the data phenotype approach for adults (aged 16-74 years) within CPRD between 1^st^ January 1997 and 31^st^ December 2023 over time and by database.

### Representativeness

In the absence of gold-standard, self-reported gender identity data in CPRD, to assess the representativeness of ascertainment using our phenotype, we compared the demographics of the trans cohort ascertained in Scotland in 2022 with the Scottish census data and the cohort ascertained as trans living in England and Wales in 2021 with demographic data from English and Welsh census (Supplementary Appendix 9). In the Scottish data, 0.07% of adults in CPRD GOLD were ascertained as trans compared with 0.47% of adults in the census. The proportion of trans identity was highest in the 16-24 years age cohort in both the census and in CPRD GOLD, although the phenotype under-ascertained trans identity in this age group (0.32% in CPRD GOLD and 1.45% in the Scottish Census).

Caution should be taken when comparing English and Welsh data, because of the concerns about the accuracy of the census data relating to gender identity. In England, the proportion ascertained as trans was lower in both CPRD GOLD and Aurum (0.03% and 0.11%) when compared to census estimates (0.64%), although the proportions observed in Aurum were closer to the census data than GOLD. In Wales, 0.07% of adults were ascertained as trans in CPRD GOLD, compared to 0.47% in the census. The patterns of age distribution seen in both CPRD GOLD and Aurum reflect those observed in the census with a higher proportion of trans identity in the younger compared to older age groups across all nations.

## Discussion

We have developed and appraised a phenotyping algorithm to ascertain trans people in CPRD GOLD and Aurum, utilising a combination of clinical codes related to gender identity, gender-affirming surgical procedure codes and sex-discordant hormonal prescribing assumed to represent gender affirming hormones. This approach has defined a cohort of over 37,000 trans people in total in CPRD between 1997 and 2023. Differing levels of certainty of ascertainment were reflected by splitting the cohort into three subgroups, with over 87% of the cohort in the group with the highest certainty of ascertainment. Across the study duration, the proportion of individuals ascertained as trans in CPRD increased overall and in both the GOLD and Aurum databases. When comparing ascertainment with our phenotype with the UK census data, application of the phenotype was found to ascertain fewer trans identities in CPRD when compared to self-reported census data from England, Wales and Scotland.

To date, a single study by Perchyk and colleagues conducted in parallel to ours has reported an approach to identifying people as trans in CPRD.^27^ A strength of their study was the development of codelists to ascertain various marginalised groups within CPRD, resulting in a single codelist of 38 codes relevant to trans people. The strength of our study is the sole focus on trans identities enabling a more rigorous approach to ascertainment of trans identities, addressing issues of potential misclassification and with more intensive PPI engagement from the trans community. Ascertainment of trans identities was greater using our ascertainment approach, with over 35,000 additional trans people ascertained. A further study in the UK determined a cohort of trans people in primary care EHRs using diagnostic codes in the representative IQVIA Medical Research Data (IMRD) database.^28^ Utilising 19 Read codes to determine trans identities in a population of over 7 million individuals between 2000 and 2018, they found 0.03% of participants were ascertained as trans. Similar to our findings, the proportion of individuals recorded as trans increased across the study period and greater proportions were seen in the young adult age groups.

Even when restricting our cohort to those ascertained with the greatest certainty, we ascertain more than 32,000 people to be trans. This is a larger cohort than any to date in CPRD and will have utility in investigating rarer health outcomes. Two further studies have reported health outcomes in trans adults using UK EHR to date, examining mortality and cancer risk factors respectively.^17,18^ Ascertainment of trans people relied on clinical codes related to gender incongruence, with 8 codes in GOLD and 24 codes in Aurum. Prescribing data was used to determine sex assigned at birth of cohort members only, instead of being used in ascertainment of trans status. Using data from 1998 to 2020, they determined 7,151 adults (aged 18 years and over) to be trans. Our approach ascertained a larger cohort of people thought to be trans within CPRD, in part reflecting the longer study duration and inclusion of more recent years where public consciousness of trans identities has increased, and the incorporation of additional codes. Although we adopt a broader approach to ascertainment, we have sought to mitigate potential adverse impact on phenotype sensitivity by implementing additional exclusion criteria for those included based on sex-discordant hormonal prescribing. Furthermore, by defining differential levels of certainty of ascertainment, we are able restrict the cohort to conduct sensitivity analyses, allowing us to examine the effect of different ascertainment approaches when using the phenotype in future analyses of health outcomes in trans people.

Similar phenotyping approaches in North America have been applied in EHRs and availability of self-reported gender identity data has allowed their validation against a gold standard. Two Canadian studies have validated data phenotypes which combine diagnostic codes with prescribing data.^11,12^ The first used multiple administrative data sources, including primary and second care data to define a trans cohort. The greatest specificity and positive predictive values (PPV) were obtained for ascertaining both trans men and trans women using either sex-discordant prescribing alone or in combination with gender-related International Classification of Disease (ICD) codes (trans men: specificity: 100%, sensitivity: 61.5%, PPV: 100%; trans women: specificity: 98.9%, sensitivity: 70.4%, PPV: 99.0%).^11^ The second study sought to define a trans cohort from the HIV-positive population of a single province, and validated ascertainment against healthcare provider reporting of gender identity.^12^ Again, the combination of diagnostic codes and prescribing data had the greatest specificity for ascertainment as trans (specificity: 99.8%, sensitivity: 27.5%, PPV: 43.2%).

Several studies have used data from the US to develop and validate phenotypes. Early approaches utilised trans-related diagnostic codes to determine individuals as trans in Medicare data and relied on confirmation of ascertainment by other diagnostic codes within the data for validation.^13,14^ Sex-discordant prescribing data were then incorporated to provide greater assurance of ascertainment.^15^ However, the lack of self-reported gender identity data in these Medicare datasets prevented the validation of these approaches.

Approaches using diagnostic codes and sex-discordant prescribing in Veterans Health Administration data have been validated by manual review of clinical free text notes in a random sample of veterans’ records.^29^ In contrast to the Canadian studies, the PPV for ascertainment by codes related to gender identity disorders was high (83%), whereas ascertainment by sex-discordant hormones alone or in combination with non-specific endocrine codes or a change in the sex marker in the EHR had lower PPV (2%). Some phenotypes have also included free text from clinical records, based on presence of relevant keywords, to establish both a cohort of trans and gender diverse patients, and trans masculine and trans feminine subgroups.^30,31^ The direct application to a UK dataset of coding approaches developed in North America is challenging, as there are differences in coding practices related to gender identity, in part due to the reliance on clinical codes to support billing by healthcare providers and practices to ensure confidentiality around trans status, as non-specific endocrine disorder codes are widely used to prevent disclosure of an individual as trans.^16^ Hence, the need to develop codelists specific to healthcare records and practices in the UK. Whilst validation data from North America gives some assurance about the representativeness of the population ascertained in CPRD, the differences in the UK context necessitate formal validation of our approach using self-reported gender identity data.

The main strength of our methodological approach was the integration of multidisciplinary professional expertise and lived experience in the development of the data phenotype. By capturing and combining the perspectives of clinicians, academics and individuals with lived experience through our clinical expert, stakeholder and public involvement groups, we have produced a robust phenotype for application in a UK primary care dataset. The inclusion of both different levels of certainty of ascertainment and subgroups based on specific gender identities will allow for nuanced subgroup and sensitivity analyses, depending on the research question for which the data phenotype is being applied.

However, there are several limitations in our phenotyping approach. First, the absence of a gold standard (self-reported gender identity data) for the CPRD population means we are unable to formally assess the sensitivity and specificity of ascertainment. Although comparison of our cohort with UK census data gives a sense of the validity of our approach, it does not represent validation. Additionally, concerns about the accuracy of the questions used to ascertain gender identity, particularly in those with lower levels of English proficiency, restrict the utility of the English and Welsh census data as a comparator.^5^ A paucity of alternate data sources capturing gender modality in the UK population mean there are few useful alternatives for assessing the representativeness of our cohort.

Healthcare data is an imperfect source for capturing trans experiences and there are several reasons why trans people may not be well represented in primary care data.^32^ First, unless there has been an explicit disclosure of trans status to a healthcare provider, trans people who do not seek gender-affirming care will not be captured. Qualitative data show many trans and non-binary people have had negative experiences when interacting with healthcare services both in the UK and internationally.^33,34^ Fear of transphobic consequences mean trans people may not choose to share information with primary care providers.^35^ Therefore, it is possible that trans people who socially transition may be incorrectly ascertained as cisgender when applying our phenotype. Whilst their exclusion might be appropriate in research specifically considering the effects of gender-affirming treatments or interventions, omission of trans people who socially transition may bias research exploring health outcomes of trans people more broadly, particularly where the effects of Minority Stress are being examined.^36^

However, there is also potential bias in the ascertainment of trans people who seek gender-affirming care. In the UK, primary care practitioners have a gatekeeping role for accessing NHS services. Therefore, people seeking NHS gender-affirming services would typically require referral from their GP, meaning documentation of their trans identity would be expected in their EHRs. Some gender clinics accept self-referrals directly from patients, meaning pursuit of gender-affirming care may not be documented in their primary care records. However, whilst initiation and early titration of prescribing may take place in gender services, transition to primary care prescribing is the typical model for sustainability purposes. Therefore, it is likely that some of this group will be captured in primary care records. Furthermore, long waiting times to access NHS care may cause trans people to turn to private healthcare providers or self-medication. Data describing self-medication practices in the UK are scarce, but survey estimates from the early 2020s suggest around 25% of trans people may be self-medicating.^37,38^ Documentation of both private prescribing and self-medication in primary care records is likely to be incomplete, meaning EHRs may not contain relevant data to allow trans people to be ascertained using our phenotyping approach.

Third, there is potential for other misclassifications in our cohort. Where trans people have amended their registered gender in healthcare records to reflect their gender identity, gender-affirming care will not be ascertained as sex-discordant in our hormonal prescribing ascertainment pathway as our approach is reliant on mismatching of the registered gender and therapies prescribed. In such cases, we are reliant on other clinical codes in the EHR to ascertain them as trans. Additionally, our approach produces a fixed inclusion in the trans cohort following ascertainment as trans. This means people who subsequently detransition may be misclassified in the trans cohort as there is, at present, no way of identifying this group in CPRD. Data estimating rates of detransition are sparse. A recent systematic review found prevalence to be less than 10% in the population using gender-affirming hormonal therapy.^39^ Therefore, we would expect such misclassification to represent a small proportion of our trans cohort.

Overall, misclassification of trans people as cisgender is likely to have a modest impact on any effect estimates because of the relative sizes of the two groups. However, cisgender people may also be misclassified as trans by our phenotype, representing a more problematic bias in application of the phenotype. We have sought to mitigate against such misclassification by adopting a conservative approach to inclusion of codes in our phenotype and adoption of additional exclusions in the sex-discordant hormonal prescribing pathways (e.g. removing individuals with diagnosis of prostate cancer).

Codes identifying non-binary people are limited in CPRD, particularly in CPRD GOLD where no codes relevant to non-binary people were identified and, even where available, their use appears minimal. Given the size of the CPRD dataset and the census estimates of non-binary identity, the ascertainment of non-binary people in CPRD was lower than expected.^3,4^ Whilst the phenotype will likely ascertain some non-binary people through codes relating to gender incongruence, these individuals may have been misclassified as trans masculine or trans feminine depending on their gender affirming treatments or may have been included in the broad gender diverse group, limiting the potential for research examining outcomes in non-binary people specifically. Omission of non-binary identities within trans health research utilising EHRs remains a significant challenge to be addressed, particularly given physical and mental health outcomes in non-binary people are particularly poorly understood.^10,40^

People with VSC were excluded from the cohort, in-keeping with other studies which have utilised phenotyping approaches. However, people with VSC may also be trans or otherwise gender diverse, and exclusion means their health outcomes cannot be studied by applying our phenotype. Similarly, exclusion of individuals with a diagnosis of prostate cancer prevents application of the phenotype to investigate prostate cancer outcomes in trans women and non-binary people. The challenges of ascertainment based on testosterone prescribing mean the representation of trans men in the cohort is reduced, as there are likely older adults where testosterone administration represents gender-affirming therapy instead of menopause-related treatment who are excluded from the cohort. In the absence of a better means of ascertaining this subgroup in CPRD data, we feel the conservative approach is justified in preventing misclassification of cisgender women as trans, although it does limit the usefulness of the phenotype in examining outcomes in older trans men. Understanding of the health of older trans people has been established as a particular knowledge gap, and whilst the phenotype will have some utility in addressing questions about aging when applied in longitudinal data, this limitation should be acknowledged.^41^

Finally, our approach to ascertaining trans identities within CPRD is inherently binary with individuals ascertained as either trans or cisgender at a single timepoint and fixed for their remaining person-time. This is at odds with the lived experience of some gender minority people who experience gender fluidity.^42^ Similarly, categorising the cohort into three gender subgroups sought to pragmatically address the limitations of existing research, where the trans population are often considered a homogenous group.^43^ Yet, there are a breadth of gender identities not adequately captured by these grouping and this should be acknowledged when applying our phenotype.^42^

## Conclusions

Despite its limitations, our phenotyping approach represents a method for application in EHR to allow investigation of health outcomes in trans people, harnessing the strengths of research using large datasets and addressing the omission of trans people in administrative data research to date in the UK. Applying this data phenotype allows utilisation of routinely collected primary care data to investigate health outcomes in trans people in the absence of variables relevant to gender identity or modality. Whilst we must recognise its limitations, this represents a positive step towards ensuring parity of representation in administrative data research for trans people and facilitates research without placing a burden of research participation on community members. The need for evidence-informed clinical practice and policy in trans healthcare is clear and urgent, and our approach goes some way to begin addressing these evidence gaps.

## Acknowledgments

This study was supported by the Scottish Government Chief Scientist Office (CAF/22/16, SPHSU17 and SPHSU18) and the UK Medical Research Council (MC_UU_00022/2 and MC_UU_00022/3). The funders had no role in the study design.

The authors would like to thank the members of the patient and participant involvement group for their time and contributions in supporting this study.

For the purpose of open access, the authors have applied a Creative Commons Attribution (CC BY) licence to any Author Accepted Manuscript version arising from this submission.

## Ethics Statement

Approval for this study was obtained from the MHRA Independent Scientific Advisory Committee (ISAC protocols 20_117R and 25_005028).

## Supplementary Appendices

Supplementary Appendix 1: Flowchart demonstrating phenotype development.

Supplementary Appendix 2: Exclusions to enhance specificity of phenotype.

Supplementary Appendix 3: Complete codelist for trans phenotype in CPRD GOLD.

Supplementary Appendix 4: Complete codelist for trans phenotype in CPRD Aurum.

Supplementary Appendix 5: Codelist for exclusions based on variation in sex characteristics.

Supplementary Appendix 6: Codelist for specific gender identity subgroups in CPRD GOLD.

Supplementary Appendix 7: Codelist for specific gender identity subgroups in CPRD Aurum.

Supplementary Appendix 8: Characteristics of the trans cohort in CPRD by specific gender identity subgroups.

Supplementary Appendix 9: Comparison of phenotype ascertainment in CPRD with the UK censuses of 2021 and 2022.

## Abbreviations

CPRD: Clinical Practice Research Datalink
EHR: Electronic health records
IMRD: IQVIA Medical Research Data
NHS: National Health Service
PPI: Patient and public involvement
VSC: Variation in sex characteristics
WPATH: World Professional Association for Transgender Health

## Data Availability Statement

Data used in this study are not publicly available and may be obtained from a third party. The study uses data from CPRD obtained under license from the UK Medicines and Healthcare products Regulatory Agency (MHRA). Researchers wishing to access CPRD data should approach CPRD directly to obtain appropriate permissions and licenses.

## AI Disclosure Statement

The authors declare that no generative AI tools were used in the preparation of this manuscript.

