## Supplemental Appendices for "Harnessing clinical codes to study health outcomes in trans people: Derivation of a transgender phenotype using UK electronic health records"

### Supplementary Appendix 1: Flowchart demonstrating phenotype development

#### **Stage 1**: Search of CPRD code browsers for relevant codes

- Clinical codes searched in each code browser: *trans*, *gender*, *dysphori*, *identity*, *assign*, *affirm*, *non-b*, *non b*, *nonb*.
- Medication codes identified from BNF chapters relevant to oestrogen and testosterone prescribing.
- Codes for exclusions on the basis of variations in sex characteristics (VSC) were also compiled.

#### **Stage 2**: Initial review of codelists

- Two clinically-trained authors reviewed the codelists and assess their clinical relevance to ascertainment of trans identities.
- 7 codes in GOLD and 10 codes in Aurum were discarded as insufficiently relevant to trans identities.

#### **Stage 3:** Review of initial codelists by multidisciplinary expert group

- Codelist were reviewed by the expert group for relevance to ascertainment as trans.
- Different levels of certainty were included in the phenotype - highlighting codes deemed independently sufficient for ascertainment as trans, and those which would require additional evidence suggesting trans identity for inclusion in the phenotype.
- Codes discarded at Stage 2 were also reviewed to seek consensus from the expert group. Agreement on their exclusion.
- Codelists for VSC exclusions were also reviewed. 7 codes in GOLD and 13 codes in Aurum were removed (related to congenital adrenal hyperplasia and gonadal dysgensis).
- Points requiring input from the patient and public involvement (PPI) group were identified.

#### **Stage 4:** Review of revised codelists by PPI group

- Feedback provided on codelists, particularly with reference to historic terminology, approaches to codes reelvant to childhood dysphoria, and approaches to approving phenotype specificity.
- Revisions of comments about the approach to ascertainment of subgroups based on gender identity.
- Revisions to terminology used throughout ascertainment process.

### Supplementary Appendix 2: Exclusions to enhance specificity of phenotype

In addition to the exclusion of individuals with variations in sex characteristics, further exclusions were applied in the ascertainment process in an attempt to improve the specificity of the ascertainment. These exclusions were informed by clinical expertise and discussion from the PPI group. The exclusion criteria and their rationale are detailed below.

**Exclusions applied in both CPRD datasets**

- Ascertainment on sex-discordant hormonal prescribing required receipt of more than one prescription and a treatment duration of greater than 6 months. Those with a single prescription or with a treatment duration of 6 months or less were excluded.

- Ascertainment on sex-discordant hormonal prescribing for individuals with male gender marker receiving oestrogen therapies: exclusion if an individual has a diagnosis of prostate cancer. The codelist used to determine a diagnosis of prostate cancer in GOLD and Aurum are detailed below. These were informed by published studies examining prostate cancer outcomes using CPRD.[1,2]

- Ascertainment on sex-discordant hormonal prescribing for individuals with female gender marker receiving testosterone therapies: Exclusion of all individuals ascertained on the basis of sex-discordant testosterone prescribing alone. This was because of concern about the potential for capturing women receiving hormone replacement therapy related to premature ovarian insufficiency or as adjunct to hormone replacement therapy for management of hypoactive sexual desire in menopause, as recommended in the Menopause: investigation and management guidance published by NICE in 2015.[3] We initially excluded all individuals with codes related to menopause or who were aged 40 years and over. However, the group ascertained by testosterone prescribing alone remained skewed to the upper limits of the age group, suggesting potential overlap with menopause-related prescribing. Furthermore, the pattern of prescribing showed increased testosterone prescribing in the late 2010s and particularly 2020s. Whilst this might reflect increased prominence of trans identities and demand for services was reflected in the ascertainment of this group, there was also increased socio-cultural awareness of menopause-related symptoms and their management in UK culture across a similar timeframe, driven in part by increased media coverage and documentaries fronted by a prominent cultural figure.[4,5] This may have driven an increase in women seeking pharmacological management of menopause symptoms. Therefore, to ensure the most conversative approach to ascertainment of trans individuals, we chose to exclude all those ascertained based on testosterone prescribing alone.

- Ascertainment on basis of childhood specific gender dysphoria related codes: exclusion if there is no evidence suggesting persistence of gender dysphoria into adulthood (as evidenced by sex-discordant hormonal prescribing or another code suggestive of trans identity).

#### Exclusions applied in CPRD Aurum Only

- Excluded if only relevant codes are as below, as suggested referral but non-engagement with gender identity services:

  12119501000006119: Referral to gender identity clinic

  **OR**

  2227021000000113: Referral to LGBT (lesbian, gay, bisexual and transgender) service

  **AND**

  12119521000006112: Did **not** attend gender identity clinic

#### Exclusions applied in CPRD GOLD Only

There were no exclusion criteria applied only in CPRD GOLD.

#### Codes for prostate cancer exclusions – CPRD GOLD

| MedCode | Term |
| --- | --- |
| 780 | Malignant neoplasm of prostate |
| 6328 | Carcinoma in situ of prostate |
| 18503 | Gleason prostate grade 2-4 (low) |
| 18612 | Gleason prostate grade 5-7 (medium) |
| 26081 | Gleason prostate grade 8-10 (high) |
| 104567 | Adenoma of prostate |

#### Codes for prostate cancer exclusions – CPRD Aurum

| MedCode | Term |
| --- | --- |
| 7827301000006119 | Hormone sensitive prostate cancer |
| 7696221000006119 | Prostate cancer metastatic to bone |
| 7074671000006114 | Hormone refractory prostate cancer |
| 6052541000006114 | Metastatic prostate cancer |
| 7074681000006112 | Castration-resistant prostate cancer |
| 7074691000006110 | Castrate-resistant prostate cancer |
| 5352561000006114 | Prostate carcinoma |
| 5352571000006119 | Prostate cancer |
| 7827321000006112 | Castration-sensitive prostate cancer |

| | |
|---|---|
| 6616721000006113 | Malignant tumour of prostate |
| 4027551000006117 | Primary malignant neoplasm of prostate |
| 7696241000006114 | Primary malignant neoplasm of prostate metastatic to bone |
| 5352541000006110 | Carcinoma of prostate |
| 5608211000006113 | Endometrioid carcinoma of prostate |
| 6565521000006119 | Adenocarcinoma of prostate |
| 6623661000006114 | Small cell carcinoma of prostate |
| 6625251000006110 | Squamous cell carcinoma of prostate with bony metastases |
| 7696231000006116 | Carcinoma of prostate with bony metastases |
| 13927471000006115 | Acinar cell cystadenocarcinoma of prostate |
| 13927961000006117 | Infiltrating duct carcinoma of prostate |
| 15037901000006117 | Primary carcinoma of prostate |
| 15041681000006111 | Primary adenocarcinoma of prostate |
| 15041601000006119 | Primary acinar cell cystadenocarcinoma of prostate |
| 15041701000006114 | Primary endometrioid carcinoma of prostate |
| 14747781000006117 | Small cell neuroendocrine carcinoma of prostate |
| 15042231000006118 | Primary small cell neuroendocrine carcinoma of prostate |
| 722361000006115 | Malignant tumour of prostate |
| 6052511000006110 | Metastasis from malignant tumour of prostate |
| 6052171000006111 | Local recurrence of malignant tumour of prostate |

### Supplementary Appendix 3: Complete codelists for trans phenotype in CPRD GOLD

#### Trans definite codes

| MedCode | Term |
| --- | --- |
| 93391 | Gender reassignment patient |
| 27765 | Gender role disorder of adolescent or adult |
| 9790 | [X]Gender identity disorders |
| 37684 | [X]Gender identity disorder, unspecified |
| 40084 | [X]Gender-role disorder NOS |
| 43836 | [X]Other gender identity disorders |
| 31124 | [X]Transsexualism |
| 66865 | Trans-sexuality with homosexual history |
| 70940 | Trans-sexuality with heterosexual history |
| 66734 | Trans-sexuality with unspecified sexual history |
| 43170 | Trans-sexuality with asexual history |
| 54206 | Trans-sexualism NOS |
| 29841 | Trans-sexualism |
| 9432 | Operation for sexual transformation NOS |
| 109031 | [V] Gender dysphoria |
| 32617 | Combined operations for transformation from female to male |
| 32772 | Combined operations for transformation from male to female |
| 9994 | Operations for sexual transformation |

#### Trans probable codes

| MedCode | Term |
| --- | --- |
| 64520 | [X]Gender identity disorder of childhood |
| 20043 | Transvestism |
| 114699 | Gender identity observations |
| 114756 | Seen in gender identity clinic |
| 64655 | [X]Childhood identity disorder |

#### Sex-discordant hormonal prescribing codes

##### Oestrogens

| Product Code | Product Name |
| --- | --- |
| 25124 | Acnocin 2000microgram/35microgram tablets (Sandoz Ltd) |
| 61962 | Acondro 0.03mg/3mg tablets (Viatris UK Healthcare Ltd) |
| 20888 | Adgyn Estro 2mg tablets (Kyowa Kirin Ltd) |
| 5486 | Aerodiol 150micrograms/dose nasal spray (Servier Laboratories Ltd) |
| 64918 | Aidulan 20microgram/75microgram tablets (Lupin Healthcare (UK) Ltd) |
| 68352 | Aidulan 30microgram/75microgram tablets (Lupin Healthcare (UK) Ltd) |
| 82230 | Akizza 75microgram/20microgram tablets (Morningside Healthcare Ltd) |
| 84160 | Akizza 75microgram/30microgram tablets (Morningside Healthcare Ltd) |
| 70179 | Alenini 150microgram/20microgram tablets (Actavis UK Ltd) |

| | |
| --- | --- |
| 70050 | Alenvona 150microgram/30microgram tablets (Teva UK Ltd) |
| 86039 | Ambelina 150microgram/30microgram tablets (Crescent Pharma Ltd) |
| 16493 | Angeliq 1mg/2mg tablets (Bayer Plc) |
| 30142 | Apstil 1mg Tablet (Berk Pharmaceuticals Ltd) |
| 35958 | Bedol 2mg tablets (ReSource Medical UK Ltd) |
| 85222 | Bijuve 1mg/100mg capsules (Theramex HQ UK Ltd) |
| 65777 | Bimizza 150microgram/20microgram tablets (Morningside Healthcare Ltd) |
| 1988 | Binovum tablets (Janssen-Cilag Ltd) |
| 1354 | Brevinor 500microgram/35microgram tablets (Pfizer Ltd) |
| 31902 | Cicafem 2000/35 tablets (Galen Ltd) |
| 1071 | Cilest 35microgram/250microgram tablets (Janssen-Cilag Ltd) |
| 49214 | Cilest 35microgram/250microgram tablets (Mawdsley-Brooks & Company Ltd) |
| 66154 | Cilique 250microgram/35microgram tablets (Gedeon Richter (UK) Ltd) |
| 58642 | Cimizt 30microgram/150microgram tablets (Morningside Healthcare Ltd) |
| 22603 | Clairette 2000/35 tablets (Kent Pharma (UK) Ltd) |
| 69098 | Cleosensa 0.03mg/3mg tablets (Actavis UK Ltd) |
| 390 | Climagest 1mg tablets (Novartis Pharmaceuticals UK Ltd) |
| 50200 | Climagest 1mg tablets (Sigma Pharmaceuticals Plc) |
| 66404 | Climagest 1mg tablets (Waymade Healthcare Plc) |
| 2111 | Climagest 2mg tablets (Novartis Pharmaceuticals UK Ltd) |
| 60637 | Climaval 1mg tablets (Lexon (UK) Ltd) |
| 1873 | Climaval 1mg tablets (Novartis Pharmaceuticals UK Ltd) |
| 51546 | Climaval 2mg tablets (Lexon (UK) Ltd) |
| 2262 | Climaval 2mg tablets (Novartis Pharmaceuticals UK Ltd) |
| 64995 | Climesse tablets (Lexon (UK) Ltd) |
| 2766 | Climesse tablets (Novartis Pharmaceuticals UK Ltd) |
| 6431 | Co-cyprindiol 2000microgram/35microgram tablets |
| 61190 | Co-cyprindiol 2000microgram/35microgram tablets (A A H Pharmaceuticals Ltd) |
| 86675 | Co-cyprindiol 2000microgram/35microgram tablets (Almus Pharmaceuticals Ltd) |
| 38500 | Co-cyprindiol 2000microgram/35microgram tablets (Fannin (UK) Ltd) |
| 19429 | Conjugat oestrogen equi and (conjugat oestrogen equi with medroxyprogesterone acetate 625 micrograms with (625 microgram with 10 mg) |
| 28601 | CONJUGATED OESTROGENS / NORGESTREL 1.25 MG TAB |
| 3960 | Conjugated oestrogens 1.25mg tablets |
| 12970 | Conjugated oestrogens 1.25mg tablets and Norgestrel 150microgram tablets |
| 12138 | Conjugated oestrogens 2.5mg tablets |
| 11934 | Conjugated oestrogens 300microgram / Medroxyprogesterone 1.5mg modified-release tablets |
| 35718 | Conjugated oestrogens 300microgram tablets |
| 69137 | Conjugated oestrogens 450microgram / Bazedoxifene 20mg modified-release tablets |
| 7917 | CONJUGATED OESTROGENS 625/NORGESTREL 500 MCG TAB |
| 11859 | Conjugated oestrogens 625microgram / Medroxyprogesterone 5mg tablets |
| 3423 | Conjugated oestrogens 625microgram tablets |
| 22741 | Conjugated oestrogens 625microgram tablets and Norgestrel 150microgram tablets |

| | |
|---|---|
| 34174 | Conjugated oestrogens equine with medroxyprogesterone acetate 625micrograms with 10mg tablets |
| 3036 | Cyclo-Progynova 2mg tablets (Viatris UK Healthcare Ltd) |
| 65711 | Daylette 0.02mg/3mg tablets (Consilient Health Ltd) |
| 20895 | Dermestril - Septem 50 patches (Kyowa Kirin Ltd) |
| 15880 | Dermestril - Septem 75 patches (Kyowa Kirin Ltd) |
| 15194 | Dermestril 100 patches (Kyowa Kirin Ltd) |
| 14580 | Dermestril 25 patches (Kyowa Kirin Ltd) |
| 15869 | Dermestril 50 patches (Kyowa Kirin Ltd) |
| 32930 | Dermestril septem 25microgram/24hr Transdermal patch (Strakan Ltd) |
| 125 | Dianette tablets (Bayer Plc) |
| 53201 | Dianette tablets (Lexon (UK) Ltd) |
| 82383 | Dianette tablets (Mawdsley-Brooks & Company Ltd) |
| 67274 | Dianette tablets (Sigma Pharmaceuticals Plc) |
| 4608 | Dianette tablets (Viatris UK Healthcare Ltd) |
| 67248 | Dianette tablets (Waymade Healthcare Plc) |
| 33098 | Diva 2000/35 tablets (Zeroderma Ltd) |
| 63725 | Dretine 0.03mg/3mg tablets (Theramex HQ UK Ltd) |
| 88011 | Drovelis 3mg/14.2mg tablets (Gedeon Richter (UK) Ltd) |
| 69756 | Duavive 0.45mg/20mg modified-release tablets (Pfizer Ltd) |
| 47281 | Elevin 150microgram/30microgram tablets (MedRx Licences Ltd) |
| 89349 | Ellanite 0.03mg/3mg tablets (Kent Pharma (UK) Ltd) |
| 3002 | Elleste Duet 1mg tablets (Exeltis UK Ltd) |
| 4207 | Elleste Duet 2mg tablets (Exeltis UK Ltd) |
| 4393 | Elleste Duet Conti tablets (Exeltis UK Ltd) |
| 64580 | Elleste Duet Conti tablets (Mawdsley-Brooks & Company Ltd) |
| 4328 | Elleste Solo 1mg tablets (Exeltis UK Ltd) |
| 4909 | Elleste Solo 2mg tablets (Exeltis UK Ltd) |
| 67666 | Elleste Solo 2mg tablets (Mawdsley-Brooks & Company Ltd) |
| 5755 | Elleste Solo MX 40 transdermal patches (Viatris UK Healthcare Ltd) |
| 9649 | Elleste Solo MX 80 transdermal patches (Viatris UK Healthcare Ltd) |
| 65312 | Eloine 0.02mg/3mg tablets (Bayer Plc) |
| 67520 | Erlibelle 30microgram/150microgram tablets (Actavis UK Ltd) |
| 67533 | Estracombi TTS patches (DE Pharmaceuticals) |
| 1183 | Estracombi TTS patches (Novartis Pharmaceuticals UK Ltd) |
| 89329 | Estraderm MX 100 patches (Mawdsley-Brooks & Company Ltd) |
| 4882 | Estraderm MX 100 patches (Norgine Pharmaceuticals Ltd) |
| 52480 | Estraderm MX 25 patches (Lexon (UK) Ltd) |
| 3387 | Estraderm MX 25 patches (Norgine Pharmaceuticals Ltd) |
| 51978 | Estraderm MX 25 patches (Stephar (U.K.) Ltd) |
| 76978 | Estraderm MX 25 patches (Waymade Healthcare Plc) |
| 3040 | Estraderm MX 50 patches (Norgine Pharmaceuticals Ltd) |
| 74840 | Estraderm MX 50 patches (Waymade Healthcare Plc) |
| 4977 | Estraderm MX 75 patches (Norgine Pharmaceuticals Ltd) |
| 206 | Estraderm TTS 100 patches (Novartis Pharmaceuticals UK Ltd) |
| 49694 | Estraderm TTS 25 patches (DE Pharmaceuticals) |

| | |
|---|---|
| 83506 | Estraderm TTS 25 patches (Lexon (UK) Ltd) |
| 988 | Estraderm TTS 25 patches (Novartis Pharmaceuticals UK Ltd) |
| 77452 | Estraderm TTS 50 patches (Dowelhurst Ltd) |
| 986 | Estraderm TTS 50 patches (Novartis Pharmaceuticals UK Ltd) |
| 67806 | Estraderm TTS 50 patches (Sigma Pharmaceuticals Plc) |
| 57514 | Estraderm TTS 50 patches (Waymade Healthcare Plc) |
| 31330 | Estradio; 5m/ml injection |
| 6041 | Estradiol 0.06% transdermal gel (750microgram per actuation) |
| 7242 | Estradiol 0.1% gel |
| 81919 | Estradiol 1.53mg/dose transdermal spray |
| 57264 | Estradiol 1.5mg / Nomegestrol 2.5mg tablets |
| 4511 | Estradiol 100mg implant |
| 21757 | Estradiol 100mg implant (Organon Laboratories Ltd) |
| 37037 | Estradiol 100micrograms/24hours transdermal patches |
| 22335 | Estradiol 100micrograms/24hr once weekly patch |
| 35742 | Estradiol 100micrograms/24hr once weekly patch |
| 16437 | Estradiol 100micrograms/24hr once weekly patch |
| 26049 | Estradiol 100micrograms/24hr twice weekly patch |
| 12773 | Estradiol 100micrograms/24hr twice weekly patch |
| 6059 | Estradiol 100micrograms/24hr twice weekly patch |
| 5759 | Estradiol 100micrograms/24hr twice weekly patch |
| 18218 | Estradiol 100micrograms/24hr twice weekly patch |
| 5514 | Estradiol 150micrograms/dose nasal spray |
| 22975 | Estradiol 1mg / Drospirenone 2mg tablets |
| 12953 | Estradiol 1mg / Dydrogesterone 5mg tablets |
| 12788 | Estradiol 1mg / Norethisterone acetate 500microgram tablets |
| 85221 | Estradiol 1mg / Progesterone 100mg capsules |
| 4956 | Estradiol 1mg tablets |
| 40848 | Estradiol 1mg transdermal gel sachets |
| 29449 | Estradiol 1mg/ml injection |
| 8837 | Estradiol 25mg implant |
| 77266 | Estradiol 25mg implant (Organon Pharma (UK) Ltd) |
| 37692 | Estradiol 25micrograms/24hours transdermal patches |
| 11430 | Estradiol 25micrograms/24hr once weekly patch |
| 15328 | Estradiol 25micrograms/24hr twice weekly patch |
| 5100 | Estradiol 25micrograms/24hr twice weekly patch |
| 6601 | Estradiol 25micrograms/24hr twice weekly patch |
| 11672 | Estradiol 25micrograms/24hr twice weekly patch |
| 15298 | Estradiol 25micrograms/24hr twice weekly patch |
| 5343 | Estradiol 25micrograms/24hr twice weekly patch |
| 5012 | Estradiol 2mg / Norethisterone acetate 1mg tablets |
| 7381 | Estradiol 2mg tablets |
| 91137 | Estradiol 2mg tablets (Exeltis UK Ltd) |
| 88970 | Estradiol 2mg tablets (Kyowa Kirin Ltd) |
| 14234 | Estradiol 37.5micrograms/24hours transdermal patches |
| 15100 | Estradiol 37.5micrograms/24hr twice weekly patch |

| | |
|---|---|
| 42515 | Estradiol 40micrograms/24 hourspatch |
| 6793 | Estradiol 40micrograms/24hours transdermal patches |
| 23152 | Estradiol 40micrograms/24hours transdermal patches and Dydrogesterone 10mg tablets |
| 77280 | Estradiol 4mg tablets |
| 40836 | Estradiol 500microgram transdermal gel sachets |
| 55551 | Estradiol 500micrograms / Dydrogesterone 2.5mg tablets |
| 2977 | Estradiol 50mg implant |
| 19135 | Estradiol 50mg implant (Organon Pharma (UK) Ltd) |
| 19974 | Estradiol 50micrograms/24hours / Levonorgestrel 7micrograms/24hours transdermal patches |
| 14950 | Estradiol 50micrograms/24hours / Norethisterone 170micrograms/24hours transdermal patches |
| 37697 | Estradiol 50micrograms/24hours transdermal patches |
| 11375 | Estradiol 50micrograms/24hr once weekly patch |
| 20155 | Estradiol 50micrograms/24hr once weekly patch |
| 18009 | Estradiol 50micrograms/24hr once weekly patch |
| 11882 | Estradiol 50micrograms/24hr twice weekly patch |
| 9268 | Estradiol 50micrograms/24hr twice weekly patch |
| 18901 | Estradiol 50micrograms/24hr twice weekly patch |
| 14792 | Estradiol 50micrograms/24hr twice weekly patch |
| 19145 | Estradiol 50micrograms/24hr twice weekly patch |
| 5005 | Estradiol 50micrograms/24hr twice weekly patch |
| 37033 | Estradiol 75micrograms/24hours transdermal patches |
| 6563 | Estradiol 75micrograms/24hr once weekly patch |
| 18502 | Estradiol 75micrograms/24hr twice weekly patch |
| 18437 | Estradiol 75micrograms/24hr twice weekly patch |
| 4721 | Estradiol 75micrograms/24hr twice weekly patch |
| 18600 | Estradiol 75micrograms/24hr twice weekly patch |
| 20135 | Estradiol 75micrograms/24hr twice weekly patch |
| 18383 | Estradiol 80micrograms/24hours transdermal patches |
| 22372 | Estradiol 80micrograms/24hours transdermal patches and Dydrogesterone 10mg tablets |
| 11157 | Estradiol and (estradiol with dydrogesterone) 1mg with (1mg with 10mg) tablets |
| 11511 | Estradiol and (estradiol with dydrogesterone) 2mg with (2mg with 10 mg) tablets |
| 11363 | Estradiol and (estradiol with dydrogesterone) 2mg with (2mg with 20mg) tablets |
| 12907 | Estradiol and (estradiol with dydrogesterone) tablets 1mg with 5mg |
| 19986 | Estradiol and (estradiol with levonorgestrel) 50mcg/24hrs with (50mcg+10mcg/24hrs) once weekly patch |
| 13945 | Estradiol and (estradiol with levonorgestrel) 80mcg/24hrs with (50mcg+20mcg/24hr) twice weekly patch |
| 24764 | Estradiol and (estradiol with norethisterone) 2mg with (2mg with 1mg) tablets |
| 14569 | Estradiol and (estradiol with norethisterone) and (estradiol) 2mg with (2mg with 1mg) tablets |
| 14596 | Estradiol and (estradiol with norethisterone) and (estradiol) triphasic forte 4mg with (4mg with 1mg) with (1mg) tablets |
| 16367 | Estradiol valerate 1mg / Medroxyprogesterone 2.5mg tablets |

| | |
| --- | --- |
| 19432 | Estradiol valerate 1mg / Medroxyprogesterone 5mg tablets |
| 2457 | Estradiol valerate 1mg tablets |
| 77967 | Estradiol valerate 1mg tablets (Viatris UK Healthcare Ltd) |
| 16392 | Estradiol valerate 2mg / Medroxyprogesterone 5mg tablets |
| 24917 | Estradiol valerate 2mg / Norethisterone 700microgram tablets |
| 7001 | Estradiol valerate 2mg tablets |
| 67659 | Estradiol valerate 2mg tablets (DE Pharmaceuticals) |
| 40618 | Estradiol valerate and (estradiol valerate with dienogest) tablets |
| 11642 | Estradiol valerate and (estradiol valerate with levonorgestrel) 1mg with (1mg with 250micrograms) tablets |
| 11297 | Estradiol valerate and (estradiol valerate with levonorgestrel) 2mg with (2mg with 75micrograms) tablets |
| 18167 | Estradiol valerate and (estradiol valerate with medroxyprogesterone acetate) with placebo 2mg with (2mg with 20mg) with 7 placebo tablets |
| 9413 | Estradiol valerate and (estradiol valerate with norethisterone) 1mg with (1mg with 1mg) tablets |
| 12713 | Estradiol valerate and (estradiol valerate with norethisterone) 2mg with (2mg with 1 mg) tablets |
| 18530 | Estradiol valerate and (estradiol valerate with norgestrel) 2mg with (2mg with 500micrograms) tablets |
| 77331 | Estradiol valerate with levonorgestrel 2mg with 75micrograms tablets |
| 12661 | Estradiol valerate with medroxyprogesterone acetate tablets |
| 54456 | Estradiol valerate with norgestrel 2mg+500micrograms tablets |
| 14027 | Estradiol with (estradiol with norethisterone acetate) 1mg with (1mg with 1mg) tablets |
| 16997 | Estradiol with (estradiol with norethisterone acetate) 2mg with (2mg with 1 mg) tablets |
| 14812 | Estradiol with (estradiol with norethisterone acetate) 50mcg/24 hr with (50mcg+170mcg/24 hr) twice weekly patch |
| 9976 | Estradiol with (estradiol with norethisterone acetate) 50mcg/24 hr with (50mcg+250mcg/24 hr) twice weekly patch |
| 41390 | Estradiol with (estradiol with norethisterone acetate) twice weekly patch |
| 63654 | Estradiol with dydrogesterone 1mg +10mg tablets |
| 6603 | Estradiol with estrone and estriol tablets |
| 8162 | Estradiol with norethisterone 0mcg/24hours(3.2mg/unit) with 1mg patch with tablet |
| 12807 | Estradiol with norethisterone acetate ( continuous combined) 2mg with 0.7mg tablets |
| 13990 | Estradiol with norethisterone acetate 50mcg/24hours(4mg/unit) with 1mg patch with tablet |
| 10096 | Estradot 100micrograms/24hours patches (Sandoz Ltd) |
| 10126 | Estradot 25micrograms/24hours patches (Sandoz Ltd) |
| 19487 | Estradot 37.5micrograms/24hours patches (Sandoz Ltd) |
| 80565 | Estradot 37.5micrograms/24hours patches (Sigma Pharmaceuticals Plc) |
| 51201 | Estradot 50micrograms/24hours patches (Necessity Supplies Ltd) |
| 10180 | Estradot 50micrograms/24hours patches (Sandoz Ltd) |
| 52174 | Estradot 50micrograms/24hours patches (Sigma Pharmaceuticals Plc) |
| 64735 | Estradot 50micrograms/24hours patches (Waymade Healthcare Plc) |

| | |
| --- | --- |
| 10076 | Estradot 75micrograms/24hours patches (Sandoz Ltd) |
| 1014 | Estrapak 50 (Novartis Pharmaceuticals UK Ltd) |
| 18311 | Estriol 250micrograms tablets |
| 5484 | Estropipate 1.5mg tablets |
| 1804 | Ethinylestradiol 10microgram tablets |
| 43533 | Ethinylestradiol 10microgram tablets (UCB Pharma Ltd) |
| 8565 | Ethinylestradiol 1mg tablets |
| 16110 | Ethinylestradiol 20microgram / Desogestrel 150microgram tablets |
| 89018 | Ethinylestradiol 20microgram / Desogestrel 150microgram tablets (A A H Pharmaceuticals Ltd) |
| 65005 | Ethinylestradiol 20microgram / Drospirenone 3mg tablets |
| 11910 | Ethinylestradiol 20microgram / Gestodene 75microgram tablets |
| 8176 | Ethinylestradiol 20microgram / Norethisterone acetate 1mg tablets |
| 7856 | Ethinylestradiol 20micrograms Tablet |
| 67338 | Ethinylestradiol 2microgram capsules |
| 18206 | Ethinylestradiol 2microgram tablets |
| 67141 | Ethinylestradiol 2microgram tablets (UCB Pharma Ltd) |
| 77055 | Ethinylestradiol 2micrograms/5ml oral suspension |
| 13248 | Ethinylestradiol 30microgram / Desogestrel 150microgram tablets |
| 65786 | Ethinylestradiol 30microgram / Desogestrel 150microgram tablets (AM Distributions (Yorkshire) Ltd) |
| 6716 | Ethinylestradiol 30microgram / Drospirenone 3mg tablets |
| 68841 | Ethinylestradiol 30microgram / Drospirenone 3mg tablets (Colorama Pharmaceuticals Ltd) |
| 89465 | Ethinylestradiol 30microgram / Drospirenone 3mg tablets (DE Pharmaceuticals) |
| 80515 | Ethinylestradiol 30microgram / Drospirenone 3mg tablets (J M McGill Ltd) |
| 7776 | Ethinylestradiol 30microgram / Gestodene 75microgram tablets |
| 6686 | Ethinylestradiol 30microgram / Levonorgestrel 150microgram tablets |
| 61808 | Ethinylestradiol 30microgram / Levonorgestrel 150microgram tablets (A A H Pharmaceuticals Ltd) |
| 18823 | Ethinylestradiol 30microgram / Norethisterone acetate 1.5mg tablets |
| 29499 | Ethinylestradiol 33.9micrograms/24hours / Norelgestromin 203micrograms/24hours transdermal patches |
| 8482 | Ethinylestradiol 35microgram / Norethisterone 1mg tablets |
| 7814 | Ethinylestradiol 35microgram / Norethisterone 500microgram tablets |
| 14601 | Ethinylestradiol 35microgram / Norgestimate 250microgram tablets |
| 71622 | Ethinylestradiol 35microgram / Norgestimate 250microgram tablets (Ennogen Healthcare Ltd) |
| 5776 | Ethinylestradiol 50microgram tablets |
| 43440 | Ethinylestradiol 50microgram tablets (UCB Pharma Ltd) |
| 88548 | Ethinylestradiol 5microgram capsules |
| 2397 | Evorel -100 100microgram/24 hr (6.4mg/unit) Transdermal patch (Janssen-Cilag Ltd) |
| 38965 | Evorel 100 patches (Theramex HQ UK Ltd) |
| 74861 | Evorel 100 patches (Waymade Healthcare Plc) |
| 2141 | Evorel -25 25microgram/24hr (1.6mg/unit) Transdermal patch (Janssen-Cilag Ltd) |

| | |
|---|---|
| 38935 | Evorel 25 patches (Theramex HQ UK Ltd) |
| 1488 | Evorel -50 50microgram/24hr (3.2mg/unit) Transdermal patch (Janssen-Cilag Ltd) |
| 74585 | Evorel 50 patches (DE Pharmaceuticals) |
| 74811 | Evorel 50 patches (Dowelhurst Ltd) |
| 66575 | Evorel 50 patches (Lexon (UK) Ltd) |
| 38932 | Evorel 50 patches (Theramex HQ UK Ltd) |
| 77657 | Evorel 50 patches (Waymade Healthcare Plc) |
| 1489 | Evorel -75 75microgram/24 hr(4.8mg/unit) Transdermal patch (Janssen-Cilag Ltd) |
| 74841 | Evorel 75 patches (Dowelhurst Ltd) |
| 38940 | Evorel 75 patches (Theramex HQ UK Ltd) |
| 84027 | Evorel Conti patches (CST Pharma Ltd) |
| 52441 | Evorel Conti patches (DE Pharmaceuticals) |
| 51688 | Evorel Conti patches (Lexon (UK) Ltd) |
| 2729 | Evorel Conti patches (Theramex HQ UK Ltd) |
| 56480 | Evorel Conti patches (Waymade Healthcare Plc) |
| 2728 | Evorel Pak (Janssen-Cilag Ltd) |
| 9234 | Evorel sequi 50microgram/24hr (3.2mg/unit) Transdermal patch (Janssen-Cilag Ltd) |
| 72036 | Evorel Sequi patches (DE Pharmaceuticals) |
| 69377 | Evorel Sequi patches (Lexon (UK) Ltd) |
| 4244 | Evorel Sequi patches (Theramex HQ UK Ltd) |
| 67318 | Evra transdermal patches (Dowelhurst Ltd) |
| 6166 | Evra transdermal patches (Gedeon Richter (UK) Ltd) |
| 77010 | Evra transdermal patches (Mawdsley-Brooks & Company Ltd) |
| 3131 | Femapak 40 (Abbott Healthcare Products Ltd) |
| 9684 | Femapak 80 (Abbott Healthcare Products Ltd) |
| 5292 | Fematrix 40 patches (Abbott Healthcare Products Ltd) |
| 9047 | Fematrix 80 patches (Abbott Healthcare Products Ltd) |
| 3471 | Femodene ED tablets (Bayer Plc) |
| 936 | Femodene tablets (Bayer Plc) |
| 4964 | Femodette tablets (Bayer Plc) |
| 3530 | Femoston 1/10mg tablets (Exeltis UK Ltd) |
| 3553 | Femoston 2/10mg tablets (Exeltis UK Ltd) |
| 76795 | Femoston 2/10mg tablets (Lexon (UK) Ltd) |
| 67774 | Femoston 2/10mg tablets (Mawdsley-Brooks & Company Ltd) |
| 65810 | Femoston 2/10mg tablets (Sigma Pharmaceuticals Plc) |
| 82445 | Femoston 2/10mg tablets (Waymade Healthcare Plc) |
| 49985 | Femoston-conti 0.5mg/2.5mg tablets (Exeltis UK Ltd) |
| 74885 | Femoston-conti 1mg/5mg tablets (DE Pharmaceuticals) |
| 5195 | Femoston-conti 1mg/5mg tablets (Exeltis UK Ltd) |
| 76820 | Femoston-conti 1mg/5mg tablets (Lexon (UK) Ltd) |
| 69143 | Femoston-conti 1mg/5mg tablets (Mawdsley-Brooks & Company Ltd) |
| 52306 | Femoston-conti 1mg/5mg tablets (Stephar (U.K.) Ltd) |
| 82522 | Femoston-conti 1mg/5mg tablets (Waymade Healthcare Plc) |
| 6177 | FemSeven 100 patches (Theramex HQ UK Ltd) |

| | |
| --- | --- |
| 71551 | FemSeven 50 patches (Lexon (UK) Ltd) |
| 2140 | FemSeven 50 patches (Theramex HQ UK Ltd) |
| 77005 | FemSeven 50 patches (Waymade Healthcare Plc) |
| 77979 | FemSeven 75 patches (Mawdsley-Brooks & Company Ltd) |
| 6082 | FemSeven 75 patches (Theramex HQ UK Ltd) |
| 87768 | FemSeven Conti patches (CST Pharma Ltd) |
| 49757 | FemSeven Conti patches (Lexon (UK) Ltd) |
| 6545 | FemSeven Conti patches (Theramex HQ UK Ltd) |
| 87597 | FemSeven Sequi 50micrograms/24hours Phase 1 patches (Theramex HQ UK Ltd) |
| 87466 | FemSeven Sequi patches (CST Pharma Ltd) |
| 77975 | FemSeven Sequi patches (Lexon (UK) Ltd) |
| 74128 | FemSeven Sequi patches (Mawdsley-Brooks & Company Ltd) |
| 9905 | FemSeven Sequi patches (Theramex HQ UK Ltd) |
| 7251 | FemTab 1mg tablets (Merck Serono Ltd) |
| 6538 | FemTab 2mg tablets (Merck Serono Ltd) |
| 16443 | FemTab Continuous tablets (Merck Serono Ltd) |
| 44457 | Gedarel 20microgram/150microgram tablets (Gedeon Richter (UK) Ltd) |
| 44336 | Gedarel 30microgram/150microgram tablets (Gedeon Richter (UK) Ltd) |
| 65224 | Generic Binovum tablets |
| 58575 | Generic Climagest 1mg tablets |
| 74583 | Generic Climagest 2mg tablets |
| 77052 | Generic Clinorette tablets |
| 67760 | Generic Cyclo-Progynova 2mg tablets |
| 56056 | Generic Elleste Duet 1mg tablets |
| 58035 | Generic Elleste Duet 2mg tablets |
| 66434 | Generic Evorel Sequi transdermal patches |
| 65475 | Generic Femodene ED tablets |
| 56081 | Generic Femoston 1/10mg tablets |
| 58516 | Generic Femoston 2/10mg tablets |
| 71112 | Generic Hormonin tablets |
| 56868 | Generic Logynon ED tablets |
| 61088 | Generic Logynon tablets |
| 51482 | Generic Microgynon 30 ED tablets |
| 77818 | Generic Novofem tablets |
| 59149 | Generic Qlaira tablets |
| 72216 | Generic Synphase tablets |
| 62530 | Generic Tridestra tablets |
| 56483 | Generic Tri-Minulet tablets |
| 56553 | Generic Trinovum tablets |
| 65009 | Generic Trisequens tablets |
| 2059 | Harmogen 1.5mg tablets (Pfizer Ltd) |
| 1922 | Hormonin Tablet (Shire Pharmaceuticals Ltd) |
| 39622 | Hormonin tablets (Advanz Pharma) |
| 17293 | Improvera 1.5mg+10mg Tablet (Pharmacia Ltd) |
| 7175 | Indivina 1mg/2.5mg tablets (Orion Pharma (UK) Ltd) |

| | |
|---|---|
| 67635 | Indivina 1mg/5mg tablets (Lexon (UK) Ltd) |
| 6861 | Indivina 1mg/5mg tablets (Orion Pharma (UK) Ltd) |
| 9671 | Indivina 2mg/5mg tablets (Orion Pharma (UK) Ltd) |
| 75977 | Juliperla 75microgram/20microgram tablets (Actavis UK Ltd) |
| 36829 | Katya 30/75 tablets (Kent Pharma (UK) Ltd) |
| 1268 | Kliofem tablets (Novo Nordisk Ltd) |
| 82493 | Kliofem tablets (Waymade Healthcare Plc) |
| 2115 | Kliovance tablets (Novo Nordisk Ltd) |
| 71740 | Leandra 30microgram/150microgram tablets (Genesis Pharmaceuticals Ltd) |
| 81656 | Lenzetto 1.53mg/dose transdermal spray (Gedeon Richter (UK) Ltd) |
| 63102 | Lestramyl 20microgram/150microgram tablets (Viatris UK Healthcare Ltd) |
| 59383 | Lestramyl 30microgram/150microgram tablets (Viatris UK Healthcare Ltd) |
| 45557 | Levest 150/30 tablets (Actavis UK Ltd) |
| 43003 | Levest 150/30 tablets (Morningside Healthcare Ltd) |
| 57181 | Lizinna 250microgram/35microgram tablets (Morningside Healthcare Ltd) |
| 1427 | Loestrin 20 tablets (Galen Ltd) |
| 1352 | Loestrin 30 tablets (Galen Ltd) |
| 2026 | Logynon ED tablets (Bayer Plc) |
| 978 | Logynon tablets (Bayer Plc) |
| 86107 | Logynon tablets (Waymade Healthcare Plc) |
| 59503 | Lucette 0.03mg/3mg tablets (Gedeon Richter (UK) Ltd) |
| 62968 | Maexeni 150microgram/30microgram tablets (Lupin Healthcare (UK) Ltd) |
| 49700 | Marvelon tablets (DE Pharmaceuticals) |
| 72630 | Marvelon tablets (Lexon (UK) Ltd) |
| 63595 | Marvelon tablets (Mawdsley-Brooks & Company Ltd) |
| 935 | Marvelon tablets (Organon Pharma (UK) Ltd) |
| 86106 | Marvelon tablets (Waymade Healthcare Plc) |
| 1774 | Menophase Tablet (Pharmacia Ltd) |
| 10967 | Menorest 37.5 patches (Novartis Pharmaceuticals UK Ltd) |
| 10946 | Menorest 50 patches (Novartis Pharmaceuticals UK Ltd) |
| 13582 | Menorest 75 patches (Novartis Pharmaceuticals UK Ltd) |
| 83320 | Mercilon 150microgram/20microgram tablets (DE Pharmaceuticals) |
| 79535 | Mercilon 150microgram/20microgram tablets (Mawdsley-Brooks & Company Ltd) |
| 1378 | Mercilon 150microgram/20microgram tablets (Organon Pharma (UK) Ltd) |
| 17756 | Mestranol 50microgram / Norethisterone 1mg tablets |
| 28811 | Mestranol with norethisterone Tablet |
| 4917 | Microgynon 30 ED tablets (Bayer Plc) |
| 41 | Microgynon 30 tablets (Bayer Plc) |
| 52443 | Microgynon 30 tablets (Mawdsley-Brooks & Company Ltd) |
| 44229 | Millinette 20microgram/75microgram tablets (Gedeon Richter (UK) Ltd) |
| 44994 | Millinette 30microgram/75microgram tablets (Gedeon Richter (UK) Ltd) |
| 977 | Minulet tablets (Wyeth Pharmaceuticals) |
| 20393 | Mixogen Tablet (Organon Laboratories Ltd) |
| 63752 | Munalea 150microgram/20microgram tablets (Lupin Healthcare (UK) Ltd) |
| 63258 | Munalea 150microgram/30microgram tablets (Lupin Healthcare (UK) Ltd) |

| | |
|---|---|
| 6596 | Norelgestromin with ethinylestradiol 203micrograms + 33.9micrograms/24hours Transdermal patch |
| 9235 | Norgestrel and conjugated oestrogens (equine) 150micrograms + 1.25mg Tablet |
| 9224 | Norgestrel and conjugated oestrogens (equine) 150micrograms + 625micrograms Tablet |
| 2856 | Norimin 1mg/35microgram tablets (Pfizer Ltd) |
| 5862 | Norinyl-1 tablets (Pfizer Ltd) |
| 13146 | Novofem tablets (Novo Nordisk Ltd) |
| 6030 | Nuvelle Continuous tablets (Bayer Plc) |
| 52813 | Nuvelle TS Phase I patches (Bayer Plc) |
| 1797 | Oestrogel 0.06% Gel (Aventis Pharma) |
| 35091 | Oestrogel Pump-Pack 0.06% gel (Besins Healthcare (UK) Ltd) |
| 54425 | Oestrogel Pump-Pack 0.06% gel (DE Pharmaceuticals) |
| 77086 | Oestrogel Pump-Pack 0.06% gel (Lexon (UK) Ltd) |
| 57548 | Oestrogel Pump-Pack 0.06% gel (Sigma Pharmaceuticals Plc) |
| 73574 | Oestrogel Pump-Pack 0.06% gel (Stephar (U.K.) Ltd) |
| 56468 | Oestrogel Pump-Pack 0.06% gel (Waymade Healthcare Plc) |
| 24972 | OESTROGENS CONJUGATED |
| 11949 | OESTROGENS CONJUGATED 25 MG INJ |
| 29580 | OESTRONE .1 MG PES |
| 19565 | ORTHO-DIENOESTROL (WITH APPLICATOR) |
| 74265 | Ovestin 250microgram Tablet (Organon Laboratories Ltd) |
| 1062 | Ovranette 150microgram/30microgram tablets (Pfizer Ltd) |
| 2354 | Ovysmen 500microgram/35microgram tablets (Janssen-Cilag Ltd) |
| 32248 | Piperazine oestrone sulphate 1.5mg with medroxyprogesterone 10mg tablet |
| 35198 | Premarin 0.3mg tablets (Pfizer Ltd) |
| 76528 | Premarin 0.625mg tablets (Mawdsley-Brooks & Company Ltd) |
| 77249 | Premarin 0.625mg tablets (Necessity Supplies Ltd) |
| 1331 | Premarin 0.625mg tablets (Pfizer Ltd) |
| 774 | Premarin 1.25mg tablets (Pfizer Ltd) |
| 2433 | Premarin 2.5mg tablets (Wyeth Pharmaceuticals) |
| 76961 | Premarin 25mg powder and solvent for solution for injection vials (Imported (Switzerland)) |
| 52101 | Premique 0.625mg/5mg tablets (Lexon (UK) Ltd) |
| 82431 | Premique 0.625mg/5mg tablets (Necessity Supplies Ltd) |
| 339 | Premique 0.625mg/5mg tablets (Pfizer Ltd) |
| 67764 | Premique 0.625mg/5mg tablets (Sigma Pharmaceuticals Plc) |
| 60932 | Premique 0.625mg/5mg tablets (Waymade Healthcare Plc) |
| 6492 | Premique Low Dose 0.3mg/1.5mg modified-release tablets (Pfizer Ltd) |
| 1760 | Prempak 0.625 Tablet (Wyeth Pharmaceuticals) |
| 34749 | Prempak 1.25 Tablet (Wyeth Pharmaceuticals) |
| 1160 | Prempak-C 0.625mg/0.15mg tablets (Pfizer Ltd) |
| 67236 | Prempak-C 0.625mg/0.15mg tablets (Sigma Pharmaceuticals Plc) |
| 76943 | Prempak-C 0.625mg/0.15mg tablets (Waymade Healthcare Plc) |
| 1161 | Prempak-C 1.25mg/0.15mg tablets (Pfizer Ltd) |
| 3179 | Progynova 1mg tablets (Bayer Plc) |
| 79899 | Progynova 1mg tablets (Sigma Pharmaceuticals Plc) |

| | |
|---|---|
| 4326 | Progynova 2mg tablets (Bayer Plc) |
| 4467 | Progynova TS 100microgram/24 hr (7.6mg/unit) Transdermal patch (Schering Health Care Ltd) |
| 9901 | Progynova TS 100micrograms/24hours transdermal patches (Bayer Plc) |
| 79064 | Progynova TS 25 25microgram/24hr (2mg/unit) Transdermal patch (Schering Health Care Ltd) |
| 57590 | Progynova TS 50 patches (Dowelhurst Ltd) |
| 4466 | Progynova TS 50microgram/24hr (3.8mg/unit) Transdermal patch (Schering Health Care Ltd) |
| 10052 | Progynova TS 50micrograms/24hours transdermal patches (Bayer Plc) |
| 40305 | Qlaira tablets (Bayer Plc) |
| 44046 | Rigevidon tablets (Gedeon Richter (UK) Ltd) |
| 3433 | Sandrena 0.10% Gel (Organon Laboratories Ltd) |
| 76443 | Sandrena 1mg gel sachets (Mawdsley-Brooks & Company Ltd) |
| 40643 | Sandrena 1mg gel sachets (Orion Pharma (UK) Ltd) |
| 57562 | Sandrena 1mg gel sachets (Waymade Healthcare Plc) |
| 40606 | Sandrena 500microgram gel sachets (Orion Pharma (UK) Ltd) |
| 37073 | Sunya 20/75 tablets (Kent Pharma (UK) Ltd) |
| 5576 | Synphase tablets (Pfizer Ltd) |
| 68515 | Teragezza 2000microgram/35microgram tablets (Morningside Healthcare Ltd) |
| 3693 | Triadene tablets (Bayer Plc) |
| 1568 | Tridestra tablets (Orion Pharma (UK) Ltd) |
| 4039 | Tri-Minulet tablets (Wyeth Pharmaceuticals) |
| 937 | Trinordiol tablets (Wyeth Pharmaceuticals) |
| 1601 | Trinovum tablets (Janssen-Cilag Ltd) |
| 44278 | TriRegol tablets (Gedeon Richter (UK) Ltd) |
| 2208 | Trisequens tablets (Novo Nordisk Ltd) |
| 65068 | Yacella 0.03mg/3mg tablets (Morningside Healthcare Ltd) |
| 697 | Yasmin tablets (Bayer Plc) |
| 52818 | Yasmin tablets (Mawdsley-Brooks & Company Ltd) |
| 60739 | Yaz tablets (Imported (United States)) |
| 56311 | Yaz tablets (Imported (United States)) |
| 70318 | Yiznell 0.03mg/3mg tablets (Lupin Healthcare (UK) Ltd) |
| 56539 | Zoely 2.5mg/1.5mg tablets (Theramex HQ UK Ltd) |
| 7388 | Zumenon 1mg tablets (Viatris UK Healthcare Ltd) |
| 82358 | Zumenon 2mg tablets (Lexon (UK) Ltd) |
| 6622 | Zumenon 2mg tablets (Viatris UK Healthcare Ltd) |

#### Testosterones

| Product Code | Product Name |
|---|---|
| 23079 | Testosterone 30mg modified-release muco-adhesive buccal tablets |
| 35464 | Testosterone 2% transdermal gel (10mg per actuation) |
| 24057 | Testosterone 6mg/24hours transdermal patches |
| 71899 | Testosterone 16.2mg/g transdermal gel (20.25mg per actuation) |
| 48708 | Testosterone 50mg/5g transdermal gel unit dose sachets |

| | |
| --- | --- |
| 71075 | Testogel 50mg/5g transdermal gel sachets (Sigma Pharmaceuticals Plc) |
| 90400 | Testosterone 20mg/g transdermal gel (23mg per actuation) refill |
| 13018 | Testosterone 200mg implant |
| 34941 | Testosterone 100mg implant (Organon Pharma (UK) Ltd) |
| 48726 | Testosterone 50mg/5g transdermal gel unit dose tube |
| 62507 | Testosterone 2.4mg/24hours transdermal patches |
| 35289 | Testosterone 300micrograms/24hours transdermal patches |
| 18774 | Testosterone 5mg/24hours (328mg/unit) patches |
| 71965 | Testogel 16.2mg/g gel (Besins Healthcare (UK) Ltd) |
| 20865 | Testoderm 6mg/24hours patches (Ferring Pharmaceuticals Ltd) |
| 74378 | Testosterone 20mg/g transdermal gel (23mg per actuation) with applicator |
| 11694 | Testosterone 50mg/5g gel |
| 86239 | Testogel 40.5mg/2.5g transdermal gel sachets (Besins Healthcare (UK) Ltd) |
| 12980 | Testosterone 5mg/24hours transdermal patches |
| 78037 | Testosterone 50mg/5g gel unit dose tube (J M McGill Ltd) |
| 6451 | Testogel 50mg/5g transdermal gel sachets (Besins Healthcare (UK) Ltd) |
| 505 | Testosterone 100mg implant |
| 11924 | Testosterone 2.5mg/24hours transdermal patches |
| 9101 | Testosterone 10mg tablets |
| 68287 | Testopatch 2.4mg/24hours transdermal patches (Imported (Greece)) |
| 86297 | Testosterone 40.5mg/2.5g transdermal gel unit dose sachets |
| 6147 | Andropatch 5mg/24hours patches (GlaxoSmithKline UK Ltd) |
| 35051 | Intrinsa 300micrograms/24hours transdermal patches (HFA Healthcare Ltd) |
| 679 | Andropatch 2.5mg/24hours patches (GlaxoSmithKline UK Ltd) |
| 17649 | Testim 50mg/5g transdermal gel (Endo Ventures Ltd) |
| 75302 | Testavan 20mg/g transdermal gel (The Simple Pharma Company UK Ltd) |
| 16973 | Striant SR 30mg muco-adhesive buccal tablets (The Urology Company Ltd) |
| 17473 | Virormone 5mg/24hr (328mg/unit) Transdermal patch (Ferring Pharmaceuticals Ltd) |
| 87456 | Androfeme 1% cream (Imported (Australia)) |
| 35381 | Tostran 2% gel (Advanz Pharma Germany GmbH) |
| 74290 | Testosterone enantate 250mg/1ml solution for injection ampoules (Alliance Healthcare (Distribution) Ltd) |
| 12588 | Testosterone enantate 250mg/1ml solution for injection ampoules |
| 63897 | Testosterone enantate 250mg/1ml solution for injection ampoules (Alliance Pharmaceuticals Ltd) |
| 4264 | Primoteston depot 250mg/ml Injection (Cambridge Laboratories Ltd) |
| 66035 | Testosterone enantate 250mg/1ml solution for injection ampoules (A A H Pharmaceuticals Ltd) |
| 10401 | Testosterone propionate 50mg/ml oily injection |
| 44197 | Testosterone propionate 100mg/2ml solution for injection ampoules |
| 28869 | Testosterone propionate 25mg/ml injection |
| 60631 | Testosterone propionate 1% cream |
| 23085 | Virormone 100mg/2ml solution for injection ampoules (Nordic Pharma Ltd) |
| 18993 | Virormone 50mg/ml Injection (Ferring Pharmaceuticals Ltd) |
| 14025 | Testosterone esters 250mg/ml oily injection |
| 11231 | Testosterone esters 100mg/ml oily injection |

| | |
| --- | --- |
| 63896 | Generic Sustanon 250mg/1ml solution for injection ampoules |
| 2685 | Sustanon 250mg/1ml solution for injection ampoules (Aspen Pharma Trading Ltd) |
| 2684 | Sustanon 100 solution for injection 1ml ampoules (Organon Laboratories Ltd) |
| 4584 | Testosterone 40mg capsules |
| 7407 | Testosterone undecanoate 1g/4ml solution for injection ampoules |
| 58880 | Testosterone undecanoate 1g/4ml solution for injection vials |
| 76999 | Restandol 40mg Testocaps (Sigma Pharmaceuticals Plc) |
| 37847 | Restandol 40mg Testocaps (Organon Pharma (UK) Ltd) |
| 3417 | Restandol 40mg capsules (Organon Laboratories Ltd) |
| 76166 | Restandol 40mg capsules (Waymade Healthcare Plc) |
| 58405 | Nebido 1000mg/4ml solution for injection vials (Grunenthal Ltd) |
| 7194 | Nebido 1000mg/4ml solution for injection ampoules (Bayer Plc) |
| 89863 | Nebido 1000mg/4ml solution for injection vials (CST Pharma Ltd) |
| 17267 | TESTOSTERONE 25 MG TAB |
| 10592 | TESTOSTERONE PROPIONATE 100 MG INJ |
| 9102 | TESTORAL SUBLINGUAL 10 MG |
| 8797 | TESTOSTERONE PROPIONATE 2 % OIN |
| 23519 | TESTOSTERONE 200 MG TAB |
| 16638 | TESTOSTERONE 100 MG TAB |
| 24863 | TESTOSTERONE ISOCAP./TESTOST.PHENYLPROP. 40 MG INJ |

### Supplementary Appendix 4: Complete codelist for trans phenotype in CPRD Aurum

#### Trans definite codes

| MedCode | Term |
| --- | --- |
| 296519014 | [X]Gender identity disorder, unspecified |
| 388031000006119 | [X]Gender-role disorder NOS |
| 296518018 | [X]Other gender identity disorders |
| 429301000006117 | [X]Transsexualism |
| 3591271000006112 | Adult gender identity disorder, sexually attracted to both sexes |
| 3382951000006118 | Adult gender identity disorder, sexually attracted to females |
| 3461981000006111 | Adult gender identity disorder, sexually attracted to males |
| 13967661000006118 | Bilateral mastectomy for female to male transsexual |
| 13967681000006111 | Bilateral mastectomy for FTM (female to male) transsexual |
| 13967671000006113 | Bilateral mastectomy for transgender male |
| 3333221000006115 | Combined operation for transformation from male to female |
| 574451000006117 | Combined operations for transformation from female to male |
| 574461000006115 | Combined operations for transformation from male to female |
| 14683541000006111 | Excision of bilateral breasts for female to male transsexual |
| 3298557013 | Female to male transsexual person on hormone therapy |
| 2158982013 | Female-to-male transsexual |
| 14090111000006119 | Gender affirming surgery |
| 13934761000006112 | Gender affirming top surgery |
| 13934771000006117 | Gender confirmation bottom surgery |
| 13934741000006113 | Gender confirmation top surgery |
| 1927781000006117 | Gender dysphoria |
| 9482931000006116 | Gender dysphoria in adolescence and adulthood |
| 296515015 | Gender identity disorder |
| 2785541000006112 | Gender identity disorder of adulthood |
| 4021031000006114 | Gender identity dysphoria |
| 9482941000006114 | Gender identity dysphoria in adolescence and adulthood |
| 12204951000006110 | Gender incongruence |
| 420552015 | Gender reassignment patient |
| 1591631000006115 | Gender reassignment patient |
| 7789711000006117 | Gender reassignment surgery |
| 295119010 | Gender role disorder of adolescent or adult |
| 7088131000006117 | History of gender assignment surgery |
| 14803331000006118 | Identifies as nonbinary gender |
| 3298519013 | Male to female transsexual person on hormone therapy |
| 2158981018 | Male-to-female transsexual |
| 2007661000006116 | Non-binary gender |
| 13509261000006115 | Non-binary gender |
| 14803361000006110 | Non-binary gender identity |
| 7789731000006111 | Operation for sexual transformation |
| 278518018 | Operation for sexual transformation NOS |
| 45781000006119 | Operations for sexual transformation |
| 278517011 | Other specified operation for sexual transformation |

| | |
|---|---|
| 7480841000006111 | Previously bisexual transsexual |
| 7480251000006114 | Previously heterosexual transsexual |
| 7480261000006111 | Previously homosexual transsexual |
| 877261000006114 | Sex transformation operat. NOS |
| 6746241000006112 | Surgically transgendered transsexual |
| 2158984014 | Surgically transgendered transsexual, female-to-male |
| 2158983015 | Surgically transgendered transsexual, male-to-female |
| 9482161000006111 | Transgender |
| 9482171000006116 | Transgender identity |
| 2158979015 | Transsexual |
| 95121000006110 | Transsexual |

#### Trans probable codes

| MedCode | Term |
|---|---|
| 14803381000006117 | Gender identity |
| 424018015 | Gender identity finding |
| 5697251000006110 | Gender identity observations |
| 14809641000006115 | Identifies as female gender |
| 14809671000006111 | Identifies as male gender |
| 12622861000006115 | Provision of information about NHS population screening programmes available to transgender and non-binary people |
| 12119501000006119 | Referral to gender identity clinic |
| 2227021000000113 | Referral to LGBT (lesbian, gay, bisexual and transgender) service |
| 2003021000006114 | Seen in gender identity clinic |
| 12119511000006116 | Seen in gender identity clinic |
| 295093014 | Transvestism |
| 9482901000006112 | Gender dysphoria in childhood |
| 3437821000006115 | Gender identity disorder of adolescence |
| 388001000006110 | Gender identity disorder of childhood |
| 9482911000006110 | Gender identity dysphoria in childhood |
| 7570841000006112 | Female gender |
| 370460015 | Feminine gender |
| 14809641000006115 | Identifies as female gender |
| 14809671000006111 | Identifies as male gender |
| 7570821000006117 | Male gender |
| 370461016 | Masculine gender |
| 14146371000006111 | Transgender health service |

#### Sex-discordant hormonal prescribing codes

#### Oestrogens

| Product Code | Product Name |
|---|---|
| 3159641000033119 | Acnocin 2000microgram/35microgram tablets (Sandoz Ltd) |
| 9220441000033113 | Acondro 0.03mg/3mg tablets (Viatris UK Healthcare Ltd) |

| | |
|---|---|
| 2173841000033114 | Adgyn Estro 2mg tablets (Kyowa Kirin Ltd) |
| 2289241000033116 | Aerodiol 150micrograms/dose nasal spray (Servier Laboratories Ltd) |
| 9307041000033115 | Aidulan 20microgram/75microgram tablets (Lupin Healthcare (UK) Ltd) |
| 9307141000033116 | Aidulan 30microgram/75microgram tablets (Lupin Healthcare (UK) Ltd) |
| 13449541000033116 | Akizza 75microgram/20microgram tablets (Morningside Healthcare Ltd) |
| 13449641000033115 | Akizza 75microgram/30microgram tablets (Morningside Healthcare Ltd) |
| 9808841000033114 | Alenini 150microgram/20microgram tablets (Actavis UK Ltd) |
| 9301341000033113 | Alenvona 150microgram/30microgram tablets (Teva UK Ltd) |
| 13713341000033113 | Ambelina 150microgram/30microgram tablets (Crescent Pharma Ltd) |
| 3290641000033118 | Angeliq 1mg/2mg tablets (Bayer Plc) |
| 3908341000033113 | Bedol 2mg tablets (ReSource Medical UK Ltd) |
| 13910241000033118 | Bijuve 1mg/100mg capsules (Theramex HQ UK Ltd) |
| 10541641000033114 | Bimizza 150microgram/20microgram tablets (Morningside Healthcare Ltd) |
| 162041000033118 | Brevinor 500microgram/35microgram tablets (Pfizer Ltd) |
| 3855841000033111 | Cicafem 2000/35 tablets (Galen Ltd) |
| 260341000033119 | Cilest 35microgram/250microgram tablets (Janssen-Cilag Ltd) |
| 10982041000033113 | Cilique 250microgram/35microgram tablets (Gedeon Richter (UK) Ltd) |
| 8248441000033114 | Cimizt 30microgram/150microgram tablets (Morningside Healthcare Ltd) |
| 3939841000033119 | Clairette 2000/35 tablets (Kent Pharma (UK) Ltd) |
| 9301641000033117 | Cleosensa 0.03mg/3mg tablets (Actavis UK Ltd) |
| 287741000033116 | Climaval 1mg tablets (Novartis Pharmaceuticals UK Ltd) |
| 287841000033114 | Climaval 2mg tablets (Novartis Pharmaceuticals UK Ltd) |
| 285441000033116 | Climesse tablets (Novartis Pharmaceuticals UK Ltd) |
| 2261641000033115 | Co-cyprindiol 2000microgram/35microgram tablets |
| 374341000033111 | Conjugated oestrogens 1.25mg tablets |
| 3193041000033118 | Conjugated oestrogens 1.25mg tablets and Norgestrel 150microgram tablets |
| 1594241000033112 | Conjugated oestrogens 2.5mg tablets |
| 3192841000033115 | Conjugated oestrogens 300microgram / Medroxyprogesterone 1.5mg modified-release tablets |
| 4118041000033114 | Conjugated oestrogens 300microgram tablets |
| 12291041000033111 | Conjugated oestrogens 450microgram / Bazedoxifene 20mg modified-release tablets |
| 3192741000033113 | Conjugated oestrogens 625microgram / Medroxyprogesterone 5mg tablets |
| 374441000033117 | Conjugated oestrogens 625microgram tablets |
| 3192941000033111 | Conjugated oestrogens 625microgram tablets and Norgestrel 150microgram tablets |
| 10611641000033111 | Daylette 0.02mg/3mg tablets (Consilient Health Ltd) |
| 2217041000033117 | Dermestril - Septem 50 patches (Kyowa Kirin Ltd) |
| 2217141000033118 | Dermestril - Septem 75 patches (Kyowa Kirin Ltd) |
| 432341000033111 | Dermestril 100 patches (Kyowa Kirin Ltd) |
| 432441000033117 | Dermestril 25 patches (Kyowa Kirin Ltd) |
| 432541000033116 | Dermestril 50 patches (Kyowa Kirin Ltd) |
| 470941000033111 | Dianette tablets (Bayer Plc) |
| 3269341000033115 | Diva 2000/35 tablets (Zeroderma Ltd) |
| 9808541000033112 | Dretine 0.03mg/3mg tablets (Theramex HQ UK Ltd) |
| 12291141000033110 | Duavive 0.45mg/20mg modified-release tablets (Pfizer Ltd) |

| | |
|---|---|
| 6116641000033112 | Elevin 150microgram/30microgram tablets (MedRx Licences Ltd) |
| 12194041000033111 | Ellanite 0.03mg/3mg tablets (Kent Pharma (UK) Ltd) |
| 508441000033118 | Elleste Duet Conti tablets (Exeltis UK Ltd) |
| 508041000033110 | Elleste Solo 1mg tablets (Exeltis UK Ltd) |
| 508141000033114 | Elleste Solo 2mg tablets (Exeltis UK Ltd) |
| 509141000033115 | Elleste Solo MX 40 transdermal patches (Viatris UK Healthcare Ltd) |
| 509241000033110 | Elleste Solo MX 80 transdermal patches (Viatris UK Healthcare Ltd) |
| 10599841000033119 | Eloine 0.02mg/3mg tablets (Bayer Plc) |
| 9302141000033119 | Erlibelle 30microgram/150microgram tablets (Actavis UK Ltd) |
| 545141000033113 | Estracombi TTS patches (Novartis Pharmaceuticals UK Ltd) |
| 546541000033110 | Estraderm MX 100 patches (Norgine Pharmaceuticals Ltd) |
| 546641000033111 | Estraderm MX 25 patches (Norgine Pharmaceuticals Ltd) |
| 546741000033119 | Estraderm MX 50 patches (Norgine Pharmaceuticals Ltd) |
| 1798141000033113 | Estraderm MX 75 patches (Norgine Pharmaceuticals Ltd) |
| 545241000033118 | Estraderm TTS 100 patches (Novartis Pharmaceuticals UK Ltd) |
| 545341000033111 | Estraderm TTS 25 patches (Novartis Pharmaceuticals UK Ltd) |
| 545441000033117 | Estraderm TTS 50 patches (Novartis Pharmaceuticals UK Ltd) |
| 3097641000033113 | Estradiol 0.06% transdermal gel (750microgram per actuation) |
| 13451141000033114 | Estradiol 1.53mg/dose transdermal spray |
| 8348341000033114 | Estradiol 1.5mg / Nomegestrol 2.5mg tablets |
| 3097741000033116 | Estradiol 100mg implant |
| 3098341000033118 | Estradiol 100micrograms/24hours transdermal patches |
| 3099741000033114 | Estradiol 150micrograms/dose nasal spray |
| 3290541000033119 | Estradiol 1mg / Drospirenone 2mg tablets |
| 3192241000033119 | Estradiol 1mg / Dydrogesterone 5mg tablets |
| 3192641000033116 | Estradiol 1mg / Norethisterone acetate 500microgram tablets |
| 13910141000033113 | Estradiol 1mg / Progesterone 100mg capsules |
| 3098041000033115 | Estradiol 1mg tablets |
| 3099541000033118 | Estradiol 1mg transdermal gel sachets |
| 3097841000033114 | Estradiol 25mg implant |
| 3098441000033112 | Estradiol 25micrograms/24hours transdermal patches |
| 3191741000033119 | Estradiol 2mg / Norethisterone acetate 1mg tablets |
| 3098141000033116 | Estradiol 2mg tablets |
| 3225741000033112 | Estradiol 37.5micrograms/24hours transdermal patches |
| 3098541000033113 | Estradiol 40micrograms/24hours transdermal patches |
| 3192041000033110 | Estradiol 40micrograms/24hours transdermal patches and Dydrogesterone 10mg tablets |
| 3099641000033117 | Estradiol 500microgram transdermal gel sachets |
| 8129141000033112 | Estradiol 500micrograms / Dydrogesterone 2.5mg tablets |
| 3097941000033118 | Estradiol 50mg implant |
| 3194641000033114 | Estradiol 50micrograms/24hours / Levonorgestrel 7micrograms/24hours transdermal patches |
| 3191841000033112 | Estradiol 50micrograms/24hours / Norethisterone 170micrograms/24hours transdermal patches |
| 3098641000033114 | Estradiol 50micrograms/24hours transdermal patches |
| 3191941000033116 | Estradiol 50micrograms/24hours transdermal patches and Norethisterone 1mg tablets |

| | |
|---|---|
| 3098741000033117 | Estradiol 75micrograms/24hours transdermal patches |
| 3098841000033110 | Estradiol 80micrograms/24hours transdermal patches |
| 3192141000033114 | Estradiol 80micrograms/24hours transdermal patches and Dydrogesterone 10mg tablets |
| 3192341000033112 | Estradiol valerate 1mg / Medroxyprogesterone 2.5mg tablets |
| 3192441000033118 | Estradiol valerate 1mg / Medroxyprogesterone 5mg tablets |
| 3099941000033112 | Estradiol valerate 1mg tablets |
| 3192541000033117 | Estradiol valerate 2mg / Medroxyprogesterone 5mg tablets |
| 3191541000033110 | Estradiol valerate 2mg / Norethisterone 700microgram tablets |
| 3100041000033111 | Estradiol valerate 2mg tablets |
| 3226241000033113 | Estradot 100micrograms/24hours patches (Sandoz Ltd) |
| 3225841000033119 | Estradot 25micrograms/24hours patches (Sandoz Ltd) |
| 3225941000033110 | Estradot 37.5micrograms/24hours patches (Sandoz Ltd) |
| 3226041000033117 | Estradot 50micrograms/24hours patches (Sandoz Ltd) |
| 3226141000033118 | Estradot 75micrograms/24hours patches (Sandoz Ltd) |
| 546441000033114 | Estrapak 50 (Novartis Pharmaceuticals UK Ltd) |
| 3100441000033119 | Estriol 1mg tablets |
| 1855641000033116 | Estropipate 1.5mg tablets |
| 3090041000033118 | Ethinylestradiol 10microgram tablets |
| 3090241000033114 | Ethinylestradiol 1mg tablets |
| 3193941000033117 | Ethinylestradiol 20microgram / Desogestrel 150microgram tablets |
| 10599741000033112 | Ethinylestradiol 20microgram / Drospirenone 3mg tablets |
| 3194541000033113 | Ethinylestradiol 20microgram / Gestodene 75microgram tablets |
| 3193641000033112 | Ethinylestradiol 20microgram / Norethisterone acetate 1mg tablets |
| 3090341000033116 | Ethinylestradiol 2microgram tablets |
| 3193841000033113 | Ethinylestradiol 30microgram / Desogestrel 150microgram tablets |
| 3194341000033118 | Ethinylestradiol 30microgram / Drospirenone 3mg tablets |
| 3193541000033111 | Ethinylestradiol 30microgram / Gestodene 75microgram tablets |
| 3194041000033115 | Ethinylestradiol 30microgram / Levonorgestrel 150microgram tablets |
| 3193741000033115 | Ethinylestradiol 30microgram / Norethisterone acetate 1.5mg tablets |
| 3194741000033117 | Ethinylestradiol 33.9micrograms/24hours / Norelgestromin 203micrograms/24hours transdermal patches |
| 3194141000033116 | Ethinylestradiol 35microgram / Norethisterone 1mg tablets |
| 3193141000033119 | Ethinylestradiol 35microgram / Norethisterone 500microgram tablets |
| 3193241000033114 | Ethinylestradiol 35microgram / Norgestimate 250microgram tablets |
| 13829441000033113 | Ethinylestradiol 50microgram gastro-resistant tablets |
| 3090141000033119 | Ethinylestradiol 50microgram tablets |
| 556741000033116 | Eugynon 30 tablets (Schering Health Care Ltd) |
| 556841000033114 | Eugynon 50 tablets (Schering Health Care Ltd) |
| 558641000033112 | Evorel 100 patches (Theramex HQ UK Ltd) |
| 558741000033115 | Evorel 25 patches (Theramex HQ UK Ltd) |
| 558541000033111 | Evorel 50 patches (Theramex HQ UK Ltd) |
| 558841000033113 | Evorel 75 patches (Theramex HQ UK Ltd) |
| 559041000033114 | Evorel Conti patches (Theramex HQ UK Ltd) |
| 2922841000033115 | Evra transdermal patches (Gedeon Richter (UK) Ltd) |
| 575541000033115 | Fematrix 40 patches (Abbott Healthcare Products Ltd) |

| | |
|---|---|
| 575341000033110 | Fematrix 80 patches (Abbott Healthcare Products Ltd) |
| 574741000033110 | Femodene tablets (Bayer Plc) |
| 1890341000033111 | Femodette tablets (Bayer Plc) |
| 8129241000033117 | Femoston-conti 0.5mg/2.5mg tablets (Viatris UK Healthcare Ltd) |
| 1922141000033113 | Femoston-conti 1mg/5mg tablets (Viatris UK Healthcare Ltd) |
| 575641000033119 | FemSeven 100 patches (Theramex HQ UK Ltd) |
| 575441000033116 | FemSeven 50 patches (Theramex HQ UK Ltd) |
| 575741000033111 | FemSeven 75 patches (Theramex HQ UK Ltd) |
| 2846541000033110 | FemSeven Conti patches (Theramex HQ UK Ltd) |
| 2950941000033111 | FemTab 1mg tablets (Merck Serono Ltd) |
| 2951041000033118 | FemTab 2mg tablets (Merck Serono Ltd) |
| 2951241000033114 | FemTab Continuous tablets (Merck Serono Ltd) |
| 5820841000033110 | Gedarel 20microgram/150microgram tablets (Gedeon Richter (UK) Ltd) |
| 5820441000033112 | Gedarel 30microgram/150microgram tablets (Gedeon Richter (UK) Ltd) |
| 709541000033113 | Hormonin tablets (Advanz Pharma) |
| 2215241000033115 | Indivina 1mg/2.5mg tablets (Orion Pharma (UK) Ltd) |
| 2215341000033113 | Indivina 1mg/5mg tablets (Orion Pharma (UK) Ltd) |
| 2215441000033119 | Indivina 2mg/5mg tablets (Orion Pharma (UK) Ltd) |
| 10645141000033113 | Juliperla 75microgram/20microgram tablets (Actavis UK Ltd) |
| 4201341000033118 | Katya 30/75 tablets (Kent Pharma (UK) Ltd) |
| 805541000033114 | Kliofem tablets (Novo Nordisk Ltd) |
| 1625541000033112 | Kliovance tablets (Novo Nordisk Ltd) |
| 12185141000033110 | Leandra 30microgram/150microgram tablets (Genesis Pharmaceuticals Ltd) |
| 13451441000033118 | Lenzetto 1.53mg/dose transdermal spray (Gedeon Richter (UK) Ltd) |
| 14040941000033112 | Lenzetto 1.53mg/dose transdermal spray (Imported (Poland)) |
| 9295641000033113 | Lestramyl 20microgram/150microgram tablets (Viatris UK Healthcare Ltd) |
| 9295741000033116 | Lestramyl 30microgram/150microgram tablets (Viatris UK Healthcare Ltd) |
| 5414341000033114 | Levest 150/30 tablets (Morningside Healthcare Ltd) |
| 3193441000033110 | Levonorgestrel 250microgram / Ethinylestradiol 30microgram tablets |
| 8494041000033118 | Lizinna 250microgram/35microgram tablets (Morningside Healthcare Ltd) |
| 850041000033115 | Loestrin 20 tablets (Galen Ltd) |
| 852341000033117 | Loestrin 30 tablets (Galen Ltd) |
| 8947241000033111 | Lucette 0.03mg/3mg tablets (Gedeon Richter (UK) Ltd) |
| 9307341000033118 | Maexeni 150microgram/30microgram tablets (Lupin Healthcare (UK) Ltd) |
| 868441000033118 | Marvelon tablets (Organon Pharma (UK) Ltd) |
| 905341000033110 | Menorest 37.5 patches (Novartis Pharmaceuticals UK Ltd) |
| 905441000033116 | Menorest 50 patches (Novartis Pharmaceuticals UK Ltd) |
| 905541000033115 | Menorest 75 patches (Novartis Pharmaceuticals UK Ltd) |
| 905141000033112 | Mercilon 150microgram/20microgram tablets (Organon Pharma (UK) Ltd) |
| 917941000033116 | Microgynon 30 tablets (Bayer Plc) |
| 5822441000033111 | Millinette 20microgram/75microgram tablets (Gedeon Richter (UK) Ltd) |
| 5821441000033115 | Millinette 30microgram/75microgram tablets (Gedeon Richter (UK) Ltd) |
| 921441000033113 | Minulet tablets (Wyeth Pharmaceuticals) |
| 9309141000033111 | Munalea 150microgram/20microgram tablets (Lupin Healthcare (UK) Ltd) |
| 9309241000033116 | Munalea 150microgram/30microgram tablets (Lupin Healthcare (UK) Ltd) |

| | |
|---|---|
| 987341000033118 | Norimin 1mg/35microgram tablets (Pfizer Ltd) |
| 999041000033113 | Oestrogel Pump-Pack 0.06% gel (Besins Healthcare (UK) Ltd) |
| 1021841000033117 | Ovestin 1mg tablets (Organon Laboratories Ltd) |
| 1021541000033119 | Ovran tablets (Wyeth Pharmaceuticals) |
| 1021641000033118 | Ovranette 150microgram/30microgram tablets (Pfizer Ltd) |
| 1021741000033110 | Ovysmen 500microgram/35microgram tablets (Janssen-Cilag Ltd) |
| 4118141000033113 | Premarin 0.3mg tablets (Pfizer Ltd) |
| 1132441000033116 | Premarin 0.625mg tablets (Pfizer Ltd) |
| 1132341000033110 | Premarin 1.25mg tablets (Pfizer Ltd) |
| 1140041000033113 | Premarin 2.5mg tablets (Wyeth Pharmaceuticals) |
| 1136041000033114 | Premique 0.625mg/5mg tablets (Pfizer Ltd) |
| 3076041000033112 | Premique Low Dose 0.3mg/1.5mg modified-release tablets (Pfizer Ltd) |
| 1134041000033118 | Progynova 1mg tablets (Bayer Plc) |
| 1134141000033119 | Progynova 2mg tablets (Bayer Plc) |
| 2739441000033118 | Progynova TS 100micrograms/24hours transdermal patches (Bayer Plc) |
| 2739341000033112 | Progynova TS 50micrograms/24hours transdermal patches (Bayer Plc) |
| 5824341000033111 | Rigevidon tablets (Gedeon Richter (UK) Ltd) |
| 13918341000033114 | Ryeqo 40mg/1mg/0.5mg tablets (Gedeon Richter (UK) Ltd) |
| 14041041000033119 | Sandrena 1mg gel sachets (Imported (Italy)) |
| 1239041000033116 | Sandrena 1mg gel sachets (Orion Pharma (UK) Ltd) |
| 1239141000033117 | Sandrena 500microgram gel sachets (Orion Pharma (UK) Ltd) |
| 10645341000033111 | Sofiperla 75microgram/30microgram tablets (Actavis UK Ltd) |
| 4201241000033111 | Sunya 20/75 tablets (Kent Pharma (UK) Ltd) |
| 10541541000033113 | Teragezza 2000microgram/35microgram tablets (Morningside Healthcare Ltd) |
| 1468741000033119 | Tridestra tablets (Orion Pharma (UK) Ltd) |
| 10541741000033117 | Yacella 0.03mg/3mg tablets (Morningside Healthcare Ltd) |
| 2731641000033115 | Yasmin tablets (Bayer Plc) |
| 5474441000033112 | Yaz tablets (Imported (United States)) |
| 11736341000033116 | Yiznell 0.03mg/3mg tablets (Lupin Healthcare (UK) Ltd) |
| 8348441000033115 | Zoely 2.5mg/1.5mg tablets (Theramex HQ UK Ltd) |
| 1563941000033116 | Zumenon 1mg tablets (Viatris UK Healthcare Ltd) |
| 1563841000033112 | Zumenon 2mg tablets (Viatris UK Healthcare Ltd) |

#### Testosterones

| Product Code | Product Name |
|---|---|
| 1418441000033113 | Testosterone 100mg implant |
| 1418541000033114 | Testosterone 200mg implant |
| 1429241000033114 | Testosterone 2.5mg/24hours transdermal patches |
| 1429341000033116 | Testosterone 5mg/24hours transdermal patches |
| 1899141000033117 | Testosterone 6mg/24hours transdermal patches |
| 1899241000033112 | Testoderm 6mg/24hours patches (Ferring Pharmaceuticals Ltd) |
| 2943741000033118 | Testosterone 50mg/5g transdermal gel unit dose sachets |
| 2943841000033111 | Testogel 50mg/5g transdermal gel sachets (Besins Healthcare (UK) Ltd) |
| 3137341000033118 | Testosterone 30mg modified-release muco-adhesive buccal tablets |

| | |
| --- | --- |
| 3270641000033114 | Testosterone 50mg/5g transdermal gel unit dose tube |
| 4124941000033114 | Testosterone 300micrograms/24hours transdermal patches |
| 5490541000033110 | Testosterone 2% transdermal gel (10mg per actuation) |
| 12457641000033117 | Testosterone 16.2mg/g transdermal gel (20.25mg per actuation) |
| 12457741000033114 | Testogel 16.2mg/g gel (Besins Healthcare (UK) Ltd) |
| 12657241000033118 | Testosterone 20mg/g transdermal gel (23mg per actuation) with applicator |
| 14006041000033116 | Testosterone 40.5mg/2.5g transdermal gel unit dose sachets |
| 14006141000033117 | Testogel 40.5mg/2.5g transdermal gel sachets (Besins Healthcare (UK) Ltd) |
| 14110341000033112 | Testosterone 1% cream |
| 14278741000033116 | Testosterone 20mg/g transdermal gel (23mg per actuation) refill |
| 71441000033118 | Andropatch 2.5mg/24hours patches (GlaxoSmithKline UK Ltd) |
| 71541000033117 | Andropatch 5mg/24hours patches (GlaxoSmithKline UK Ltd) |
| 3137441000033112 | Striant SR 30mg muco-adhesive buccal tablets (The Urology Company Ltd) |
| 3270741000033117 | Testim 50mg/5g transdermal gel (Endo Ventures Ltd) |
| 4125041000033114 | Intrinsa 300micrograms/24hours transdermal patches (HFA Healthcare Ltd) |
| 5490641000033111 | Tostran 2% gel (Advanz Pharma Germany GmbH) |
| 12641441000033112 | Testavan 20mg/g transdermal gel (The Simple Pharma Company UK Ltd) |
| 14108941000033112 | Androfeme 1% cream (Imported (Australia)) |
| 14278841000033114 | Testavan 20mg/g transdermal gel refill (The Simple Pharma Company UK Ltd) |
| 1391941000033119 | Sustanon 250mg/1ml solution for injection ampoules (Aspen Pharma Trading Ltd) |
| 3107441000033118 | Testosterone enantate 250mg/1ml solution for injection ampoules |
| 1391841000033110 | Sustanon 100 solution for injection 1ml ampoules (Organon Laboratories Ltd) |
| 1419041000033112 | Testosterone propionate 100mg/2ml solution for injection ampoules |
| 2641941000033115 | Testosterone propionate 1% cream |
| 1517441000033116 | Virormone 100mg/2ml solution for injection ampoules (Nordic Pharma Ltd) |
| 1414741000033111 | Testosterone 40mg capsules |
| 3245841000033116 | Testosterone undecanoate 1g/4ml solution for injection ampoules |
| 4435441000033119 | Restandol 40mg Testocaps (Organon Pharma (UK) Ltd) |
| 8614341000033117 | Testosterone undecanoate 1g/4ml solution for injection vials |
| 1155741000033118 | Restandol 40mg capsules (Organon Laboratories Ltd) |
| 3245941000033112 | Nebido 1000mg/4ml solution for injection ampoules (Bayer Plc) |
| 8614441000033111 | Nebido 1000mg/4ml solution for injection vials (Grunenthal Ltd) |
| 1119941000033112 | Primoteston Depot Injection 250 mg/ml |
| 1419741000033110 | Testosterone Propionate Injection 10 mg/ml |
| 1420341000033113 | Testosterone Propionate Injection 25 mg/ml |
| 1420441000033119 | Testosterone Propionate Injection 50 mg/ml |
| 3865741000033112 | Testosterone Implant 25 mg |
| 4161941000033117 | Testosterone Gel 2 %, 60 gram Multi-Dose Dispenser |
| 4162041000033111 | Testosterone Gel 2 %, 3 x 60 gram Multi-Dose Dispenser |

### Supplementary Appendix 5: Codelist for exclusions based on variation in sex characteristics

#### GOLD

| MedCode | Term |
| --- | --- |
| 93135 | Pseudohermaphrodite, male with adrenocortical disorder |
| 54216 | Male pseudohermaphroditism |
| 50066 | Indeterminate sex or pseudohermaphroditism NOS |
| 113523 | Chimera 46XX/46XY, true hermaphrodite |
| 48532 | Pseudohermaphrodite NOS |
| 64539 | Female pseudohermaphroditism |
| 46264 | True hermaphroditism |
| 97883 | False hermaphrodite |
| 49246 | 46XX true hermaphrodite |
| 27395 | Indeterminate sex and pseudohermaphroditism |
| 108922 | Wilms' tumour + nephrotic syndrome + pseudohermaphroditism |
| 112548 | Nephrotic syndrome with pseudohermaphroditism |
| 29508 | Indeterminate sex NOS |
| 64945 | Turner's phenotype, partial X deletion karyotype |
| 53168 | Turner's syndrome NOS |
| 109385 | Turner's,karyotype 46X + abnorm. sex chromosome,not iso(Xq) |
| 92599 | Turner's phenotype, karyotype 46X iso (Xq) |
| 40570 | Turner's,mosaic, 45X/other cell line with abn.sex chromosome |
| 98244 | Turner's phenotype, karyotype normal |
| 4943 | Turner's syndrome |
| 51868 | Turner's phenotype, mosaicism 45X/46XX or 45X/46XY |
| 97871 | Turner's phenotype, ring chromosome karyotype |
| 109386 | [X]Other variants of Turner's syndrome |
| 30721 | Turner's phenotype, karyotype 45X |
| 65206 | Turner's phenotype, other variant karyotypes |
| 96257 | Klinefelter's syndrome, male with 46XX karyotype |
| 67854 | Klinefelter's syndrome,male with more than two X chromosomes |
| 68109 | Klinefelter's syndrome, XY/XXY mosaic |
| 59439 | Klinefelter's syndrome NOS |
| 54490 | Klinefelter's phenotype, karyotype 47XXY |
| 91262 | Klinefelter's syndrome, XXYY |
| 56545 | Klinefelter's syndrome, XXXY |
| 62414 | Klinefelter's syndrome, XXXXY |
| 11948 | XXY syndrome |
| 32783 | Mosaic XO/XX |
| 64578 | Mosaic XY/XXY |
| 105345 | Mosaic including XXXXY |
| 32782 | XXX syndrome |
| 56763 | Chimera 46XX/46XY |
| 59957 | Other specified sex chromosome anomaly |
| 55119 | Sex chromosome mosaicism |
| 4376 | Sex chromosome abnormality, male phenotype, unspecified |

| | |
| --- | --- |
| 65983 | Sex chromosome mosaicism NOS |
| 1933 | Other sex chromosome anomaly |
| 34667 | Sex chromosome anomaly NOS |
| 99129 | Other sex chromosome abnormality NOS |
| 70365 | Additional sex chromosome |
| 37484 | Male with structurally abnormal sex chromosome |
| 102328 | Absence of sex chromosome |

#### Aurum

| MedCode | Term |
| --- | --- |
| 15516019 | Female pseudohermaphroditism |
| 178565013 | Male pseudohermaphroditism |
| 314205015 | Indeterminate sex or pseudohermaphroditism NOS |
| 356304015 | Pseudohermaphrodite, male with adrenocortical disorder |
| 377946011 | False hermaphrodite |
| 400865010 | Indeterminate sex and pseudohermaphroditism |
| 400868012 | Pseudohermaphrodite NOS |
| 478924017 | True hermaphrodite |
| 3533561010 | Male pseudohermaphroditism due to 5-alpha-reductase deficiency |
| 198371000006112 | Pseudohermaphrodite,female with adrenocortical disorder |
| 434851000006112 | 46XX true hermaphrodite |
| 550511000006111 | Chimera 46XX/46XY, true hermaphrodite |
| 1847541000006113 | Wilms' tumour and nephrotic syndrome with pseudohermaphroditism |
| 3722141000006114 | Pseudohermaphroditism |
| 4831551000006114 | 46, XX true hermaphrodite |
| 5112821000006117 | Hermaphroditism |
| 315435019 | Turner's phenotype, karyotype normal |
| 315803010 | Turner syndrome |
| 378514015 | Turner's phenotype, partial X deletion karyotype |
| 400962014 | Turner's syndrome NOS |
| 400961019 | Turner's phenotype, other variant karyotypes |
| 491780017 | Turner's syndrome |
| 83611000006111 | Turner's phenotype, karyotype 45X |
| 83621000006115 | Turner's phenotype, karyotype 46X iso (Xq) |
| 83641000006110 | Mosaic Turner syndrome |
| 83671000006119 | Turner's phenotype, ring chromosome karyotype |
| 83711000006115 | Turner's,karyotype 46X + abnorm. sex chromosome,not iso(Xq) |
| 893491000006119 | Gonadal dysgenesis - Turner |
| 7662621000006115 | XO - Turner's syndrome |
| 2163148019 | XXY syndrome |
| 222131000000110 | Klinefelter's syndrome, XXXY |
| 222141000000118 | Klinefelter's syndrome, XXXXY |
| 550501000006113 | Chimera 46, XX; 46, XY |
| 753551000006117 | XXY Klinefelter's syndrome |
| 753581000006113 | Klinefelter's syndrome, male with 46XX karyotype |

| | |
| --- | --- |
| 3774071000006113 | XXXY syndrome |
| 4831401000006114 | Klinefelter's syndrome - male with 46 XX karyotype |
| 5571371000006116 | Klinefelter's syndrome XXXY |
| 5571391000006115 | Klinefelter's syndrome XXXXY |
| 6718291000006110 | Klinefelter's syndrome, XXY |
| 6718301000006111 | XXY syndrome |
| 6718311000006114 | Klinefelter's syndrome karyotype 47 XXY |
| 13497341000006114 | 49,XXXYY syndrome |
| 14135001000006110 | 46,XX testicular disorder of sex development |
| 6686751000006119 | XXYY syndrome |
| 14197081000006117 | Klinefelter syndrome, male with 46,XX karyotype |
| 14800211000006110 | 46,XX ovotesticular disorder of sex development |
| 1228249015 | Karyotype 47, XXX |
| 315474014 | Mosaic including XXXXY |
| 315805015 | [X]Other male with 46,XX karyotype |
| 315473015 | Mosaic XY/XXY |
| 315472013 | Mosaic XO/XX |
| 315464011 | Klinefelter's syndrome, XY/XXY mosaic |
| 315463017 | Klinefelter's syndrome, XXYY |
| 58597010 | XXX syndrome |
| 3709351000006111 | XX males |
| 400867019 | Indeterminate sex NOS |
| 11433811000006113 | Indeterminate sex |
| 315471018 | Mosaic XO/XY |
| 315470017 | Sex chromosome mosaicism |
| 315475010 | Sex chromosome mosaicism NOS |
| 315468014 | Other sex chromosome anomaly |
| 315469018 | Additional sex chromosome |
| 315488013 | Other sex chromosome abnormality NOS |
| 315489017 | Sex chromosome anomaly NOS |
| 315808018 | Sex chromosome abnormality - male phenotype |
| 378489019 | Absence of sex chromosome |
| 378519013 | Male with structurally abnormal sex chromosome |
| 400964010 | Other specified sex chromosome anomaly |
| 146291000006110 | Sex chromosome abnormality, male phenotype, unspecified |
| 413821000006114 | [X]Other specif sex chromosome abnormalit, female phenotype |
| 413831000006112 | [X]Other specif sex chromosome abnormalit, male phenotype |
| 4831381000006114 | Karyotype 46, X with abnormal sex chromosome except iso (Xq) |
| 5340081000006113 | Sex chromosome abnormality - female phenotype |
| 5340171000006111 | Male with sex chromosome mosaicism |

### Supplementary Appendix 6: Codelist for specific gender identity subgroups in CPRD GOLD

| **Group** | **Codes** |
| --- | --- |
| Trans feminine | Relevant clinical codes in GOLD:<br>• 32772: Combined operations for transformation from male to female<br><br>**OR**<br><br>Feminising gender-affirming therapies (e.g. oestrogen based.) |
| Trans masculine | Relevant clinical codes in GOLD:<br>• 32617: Combined operation for transformation from female to male<br><br>**OR**<br><br>Masculinising gender-affirming therapies (e.g. testosterone based.) |
| Non-binary | No specific codes identified. |

### Supplementary Appendix 7: Codelist for specific gender identity subgroups in CPRD Aurum

| Group | Codes |
| --- | --- |
| Trans feminine | Relevant clinical codes in Aurum:<br>• 3333221000006115: Combined operation for transformation from male to female<br>• 2158983015: Surgically transgendered transsexual, male-to-female<br>• 574461000006115: Combined operations for transformation from male to female<br>• 7570841000006112: Female gender<br>• 370460015: Feminine gender<br>• 14809641000006115: Identifies as female gender<br>• 3298519013: Male to female transsexual person on hormone therapy<br>• 2158981018: Male-to-female transsexual<br><br>**OR**<br><br>Feminising gender-affirming therapies (e.g. oestrogen based.) |
| Trans masculine | Relevant clinical codes in Aurum:<br>• 13967661000006118: Bilateral mastectomy for female to male transsexual<br>• 13967681000006111: Bilateral mastectomy for FTM (female to male) transsexual<br>• 13967671000006113: Bilateral mastectomy for transgender male<br>• 574451000006117: Combined operations for transformation from female to male<br>• 14683541000006111: Excision of bilateral breasts for female to male transsexual<br>• 3298557013: Female to male transsexual person on hormone therapy<br>• 3298557013: Female-to-male transsexual<br>• 370461016: Identifies as male gender<br>• 7570821000006117: Male gender<br>• 370461016: Masculine gender<br>• 2158984014: Surgically transgendered transsexual, female-to-male<br><br>**OR**<br><br>Masculinising gender-affirming therapies (e.g. testosterone based.) |
| Non-binary | Relevant clinical codes in Aurum:<br>• 2007661000006116: Non-binary gender<br>• 13509261000006115: Non-binary gender<br>• 14803361000006110: Non-binary gender identity |

### Supplementary Appendix 8: Characteristics of the trans cohort in CPRD by specific gender identity subgroups.

| **Characteristic** | **Trans masculine** | **Trans feminine** | **Otherwise gender diverse** | **Non-binary** *(CPRD Aurum only)* |
| --- | ---: | ---: | ---: | ---: |
| **n** | 5,272 | 4,813 | 26,100 | 917 |
| **Total person-years of follow up** | 21,465.9 | 21,608.6 | 87,994.9 | 1,532.1 |
| **Mean duration of follow up** (years) | 4.1 | 4.5 | 3.4 | 1.7 |
| **Year of ascertainment** (n, %) | | | | |
| 1997-1999 | 42 (0.8) | 292 (6.1) | 371 (1.4) | * |
| 2000-2004 | 247 (4.7) | 345 (7.2) | 1,082 (4.1) | * |
| 2005-2009 | 517 (9.8) | 322 (6.7) | 1,705 (6.5) | * |
| 2010-2014 | 652 (12.4) | 598 (12.4) | 3,983 (15.3) | * |
| 2015-2019 | 1,812 (34.4) | 1,575 (32.7) | 8,805 (33.7) | 178 (19.4) |
| 2020-2023 | 2,002 (38.0) | 1,681 (34.9) | 10,154 (38.9) | 736 (80.3) |
| **Mean age** (years) | 28.4 | 34.6 | 28.7 | 26.2 |
| **Age** (n, %) | | | | |
| 16-24 years | 2,552 (48.4) | 1,821 (37.8) | 14,537 (55.7) | 576 (62.8) |
| 25-39 years | 2,161(41.0) | 1,455 (30.2) | 6,842 (26.2) | 266 (29.0) |
| 40-59 years | 435 (8.3) | 1,166 (24.2) | 3,983 (15.3) | 54 (5.9) |
| 60-74 years | 124 (2.4) | 371 (7.7) | 738 (2.8) | 21 (2.3) |
| **Year of Birth** (n, %) | | | | |
| 1920 – 1939 | 7 (0.1) | 109 (2.3) | 75 (0.3) | 0 (0) |
| 1940 – 1959 | 175 (3.3) | 716 (14.9) | 1,793 (6.9) | 21(2.3) |
| 1960 – 1979 | 1,040 (19.7) | 1,128 (23.4) | 4,739 (18.2) | 55 (6.0) |
| 1980 – 1999 | 3,129 (59.4) | 2,282 (47.4) | 13,329 (51.1) | 535 (58.3) |
| 2000 – 2007 | 921 (17.5) | 578 (12.0) | 6,164 (23.6) | 306 (33.4) |
| **Practice region** (n, %) | | | | |
| England | 5,064 (96.1) | 4,324 (89.8) | 23,664 (90.7) | 917 (100) |
| Scotland | 167 (3.2) | 386 (8.0) | 1,165 (4.5) | n/a |
| Wales | 41 (0.8) | 103 (2.1) | 1,271 (4.9) | n/a |

* Suppressed due to small numbers.

#### Supplementary Appendix 9: Comparison of phenotype ascertainment in CPRD with the UK censuses of 2021 and 2022.

The census in England and Wales in 2021and in Scotland in 2022 sought to estimate the proportion of trans people in each country, based on self-reporting of gender identity.[6,7] The questions used to ascertain trans status were different in the two censuses, meaning the estimates are not directly comparable. It is also important to reiterate the critique of the census data collected in England and Wales, where concerns about its accuracy (particularly in individuals whose main language was not English) have led to their downgrading by the Office for Statistics Regulation from accredited official statistics to official statistics in development.[8]

The categories used to describe minoritised gender identities were also different in the census output. Both censuses allowed for those who reported trans identity to entry a free-text description of their specific gender identity. The English and Welsh census used five categories to report gender identities which did not align with sex assigned at birth: trans woman, trans man, non-binary, all other gender identities, gender identity different from sex registered at birth but no specific identity given. The Scottish census also used five categories: trans man, trans woman, non-binary, trans status or history: not otherwise specified, other trans status or history. For comparison of our CPRD estimates with the census data, we have used the above groupings to give an estimate of the whole trans population, which will include individuals who identify as non-binary or other minority gender identities.

| | CPRD GOLD: proportion ascertained as trans (%) | CPRD Aurum: proportion ascertained as trans (%) | Census estimate (%) |
| --- | --- | --- | --- |
| **England (2021)** | | | |
| All trans adults (aged 16-64 years) | 0.03 | 0.11 | 0.64 |
| Trans people aged 16-24 years | 0.04 | 0.26 | 1.00 |
| Trans people aged 25-34 years | 0.04 | 0.13 | 0.77 |
| Trans people aged 35-49 years | 0.02 | 0.06 | 0.61 |
| Trans people aged 50-64 years | 0.02 | 0.05 | 0.37 |
| **Wales (2021)** | | | |
| All trans adults (aged 16-64 years) | 0.07 | n/a | 0.47 |
| Trans people aged 16-24 years | 0.20 | n/a | 0.95 |
| Trans people aged 25-34 years | 0.11 | n/a | 0.62 |
| Trans people aged 35-49 years | 0.03 | n/a | 0.35 |
| Trans people aged 50-64 years | 0.03 | n/a | 0.24 |
| **Scotland (2022)** | | | |
| All trans adults (aged 16 -74 years) | 0.07 | n/a | 0.47 |

| | | | |
|---|---|---|---|
| Trans people aged 16-24 years | 0.32 | n/a | 1.45 |
| Trans people aged 25-39 years | 0.07 | n/a | 0.60 |
| Trans people aged 40-59 years | 0.03 | n/a | 0.19 |
| Trans people aged 60-74 years | 0.01 | n/a | 0.12 |

Note: Different age groups are used to describe the populations in England and Wales compared to Scotland. This reflects differences in the reporting of census data between the nations, and the CPRD population has been restricted accordingly to allow for comparison.

### Supplementary Appendices: References

1. Tan EH, Burn E, Barclay NL, et al. Incidence, Prevalence, and Survival of Prostate Cancer in the UK. JAMA Network Open 2024;7(9):e2434622–e2434622. DOI: 10.1001/jamanetworkopen.2024.34622.
2. Somathilake G, Ford E, Armes J, et al. Evaluating the quality of prostate cancer diagnosis recording in CPRD GOLD and CPRD Aurum primary care databases for observational research: A study using linked English electronic health records. Cancer Epidemiology 2025;94:102715. DOI: https://doi.org/10.1016/j.canep.2024.102715.
3. National Institute for Health and Care Excellence. Menopause: identification and management NICE guidelince NG23. https://www.nice.org.uk/guidance/ng232024.
4. Jermyn D. Whose menopause revolution? Investigating the UK’s ‘Davina effect’ and the contemporary menopause market. European Journal of Cultural Studies 2025;28(4):1039–1057. DOI: 10.1177/13675494241287931.
5. Orgad S, Rottenberg C. The menopause moment: The rising visibility of ‘the change’ in UK news coverage. European Journal of Cultural Studies 2024;27(4):519–539. DOI: 10.1177/13675494231159562.
6. Office for National Statistics. Gender identity, England and Wales: Census 2021. 06/01/2023 2023. (https://www.ons.gov.uk/peoplepopulationandcommunity/culturalidentity/genderidentity/bulletins/genderidentityenglandandwales/census2021).
7. National Records for Scotland. Scotland's Census 2022 - Sexual orientation and trans status or history. (https://www.scotlandscensus.gov.uk/2022-results/scotland-s-census-2022-sexual-orientation-and-trans-status-or-history/).
8. Office for Statistics Regulation. Final report: Review of statistics on gender identity based on data collected as part of the 2021 England and Wales Census (produced by the Office for National Statistics. 2024.
